# Plasma protein signatures of antidepressant use and their overlap with other medications in the UK Biobank

**DOI:** 10.64898/2026.12.20.26371069

**Authors:** Pengyao Ping, K. Oliver Schubert, Vijayaprakash Suppiah, Fekade B. Sime, Scott R. Clark, Azmeraw T. Amare

## Abstract

Antidepressants are among the most widely prescribed medicines, yet their efficacy is highly variable, and their systemic molecular effects remain poorly defined. Here, we conducted proteome-wide association studies (PWASs) of 2,920 plasma proteins in 16,995 UK Biobank participants (3,399 antidepressant users and 13,596 controls) and compared the antidepressant-associated proteomic signature with those associated with exposure to 37 non-antidepressant medication classes. The primary PWAS identified 316 proteins significantly associated with antidepressant use. The strongest associations were observed for CCER2, LGALS3, GPA33, EPCAM and CEACAM5 (positive associations) and for ESM1, MSTN, WFIKKN1, LRRN1 and WIF1 (negative associations). PWASs of selective serotonin reuptake inhibitor use and tricyclic antidepressant use identified 167 and 190 associated proteins, respectively, with only 33 in common. Pathway, upstream regulator and network analyses predicted activation of inflammatory, coagulation and insulin-like growth factor signalling, with TNF, IFNG, NF-κB and AKT as key regulatory hubs. Of the 316 proteins, 311 were also associated with exposure to at least one non-antidepressant medication class, and 39 (e.g., RBFOX3, GDF15, WFDC2, NPC2, OCLN and TFF3) were associated with ten or more classes. Overall, our findings suggest that antidepressant use is associated with systemic biological effects beyond canonical neurotransmitter systems, and that these effects overlap substantially with those of non-antidepressant drug classes, pointing to shared mechanisms and potential drug-repurposing opportunities.

## Introduction

Major depressive disorder (MDD)[1] and related mood and anxiety disorders[2] impose a substantial global public health burden, accounting for approximately 4.9% of the total global disease burden as measured by disability-adjusted life years (DALYs)[3]. They rank among the top ten causes of years lived with disability (YLDs) worldwide[4]. These disorders are also highly comorbid with other psychiatric conditions and somatic illnesses such as cardiometabolic disease[5], inflammatory diseases[6] and chronic pain[7, 8], which complicates treatment and worsens prognosis.

Antidepressants are widely prescribed for the treatment of MDD, generalised anxiety disorder[9], and other indications, including neuropathic pain[10], sleep disorders[11], and migraine[12–14]. More than 45 antidepressants are approved worldwide[15–17], grouped into classes that include selective serotonin reuptake inhibitors (SSRIs), serotonin-norepinephrine reuptake inhibitors (SNRIs), tricyclic antidepressants (TCAs), monoamine oxidase inhibitors (MAOIs), and atypical agents[15]. SSRIs are recommended as first-line pharmacological treatment for MDD in Australia[17], the US[18], the UK[13, 19], and Canada[20].

Antidepressant use has increased substantially worldwide, with defined daily doses per 1,000 inhabitants per day rising from about 52 in 2010 to nearly 70 in 2020[21]. In Australia, antidepressant dispensing increased by 40% between 2013 and 2021, and approximately 3.4 million people (∼13% of the population) were dispensed an antidepressant in 2023–24[22]. In the UK, antidepressant prescribing doubled between 2010 and 2023[23]. In a recent 50-state survey in the US, 16.6% of 30,115 respondents (surveyed between 10 April and 27 May 2025) reported current antidepressant use[24].

Despite their widespread use, the efficacy of antidepressants remains suboptimal. Only about 30–37% of patients achieve remission with first-line treatment[25], and 30–40% develop treatment-resistant depression, defined as failure to respond to two or more antidepressant trials within the same treatment episode[26]. Multiple factors contribute to poor treatment outcomes, including the intrinsic pharmacological properties of the medications[27], challenges in medication selection in the presence of comorbidities[28], and inter-individual variability in patients’ biological characteristics[29, 30]. Together, these factors underscore the complexity of achieving optimal therapeutic outcomes and highlight the need to elucidate the biological basis of non-response and treatment resistance and to identify novel targets for the development of more effective antidepressant therapies.

Currently, there are no validated pre-treatment biomarkers to support clinical decision-making for antidepressant selection[31]. The precise biological mechanisms underlying antidepressant efficacy, inter-individual response variability, and common adverse effects remain incompletely characterised, particularly in real-world settings of polypharmacy and multimorbidity, in which drug-specific effects are difficult to disentangle.

Emerging proteomic technologies offer an opportunity to address these long-standing knowledge gaps. Circulating proteins provide a dynamic readout of biological state, reflecting disease activity, lifestyle and behavioural factors, comorbidities and the pharmacodynamic effects of medications[32–34]. Capturing these protein-level changes may help to elucidate disease mechanisms and to identify biomarkers that predict treatment outcomes[35]. To date, however, relatively few studies have investigated proteomic signatures associated with antidepressant use and treatment outcomes[36–38]. Additionally, accumulating evidence suggests that disease risk and medication use share proteins and biological mechanisms[39]; examining shared proteomic signatures therefore offers an opportunity for drug repurposing[40]. For example, glucagon-like peptide-1 receptor agonists (GLP-1 RAs), commonly used to treat type 2 diabetes and obesity, have demonstrated neurotrophic and anti-inflammatory effects in preclinical studies, suggesting their potential as novel antidepressants that target metabolic pathways linked to depression[41]. Systematically characterising the overlap in plasma proteomic signatures between antidepressants and non-antidepressant medication classes could inform drug repurposing strategies and help identify convergent mechanisms of therapeutic action.

In this study, leveraging large-scale proteomic data together with self-reported medication use at the time of blood sampling and linked primary care records, we conducted proteome-wide association studies (PWASs) of 2,920 plasma proteins with antidepressant use, with SSRI and TCA use, and with individual antidepressants, adjusting for co-medication, in the UK Biobank (UKB). We then performed PWASs of 37 non-antidepressant medication classes and compared their proteomic signatures, enriched pathways, predicted upstream regulators and interaction networks with those of antidepressant use. This study may provide insight into the biological processes associated with antidepressant use, inform follow-up studies of drug action and potential off-target effects, help prioritise plasma proteins for evaluation as biomarkers of medication exposure, and generate hypotheses for drug repurposing.

## Methods

### Overview of the study cohort

This study used data from the UKB, a population-based cohort of more than 500,000 participants recruited between 2006 and 2010[42]. At baseline, participants completed detailed questionnaires on health, lifestyle, and medication use, and provided biological samples. For the present analyses, we included 38,950 participants with both self-reported medication use (data field 20003) and plasma proteomic measurements. Participant selection is summarised in *Supplementary Figure 1* and described below. All participants in the UKB provided informed consent, and ethical approval was obtained from the National Information Governance Board for Health and Social Care and the North West Multi-Centre Research Ethics Committee.

### Plasma protein measurements

Plasma protein levels were quantified in samples collected at the baseline assessment (2006–2010) from approximately 53,000 participants. After standard UKB sample quality control procedures, 2,923 unique proteins were measured between April 2021 and February 2022 using the Olink Explore 3072 proximity extension assay (PEA) platform across eight Olink panels (cardiometabolic I–II, inflammation I–II, neurology I–II, and oncology I–II). Inter- and intra-plate coefficients of variation were <20% and <10%, respectively.

### Medication use

Medication use was ascertained at the baseline assessment (2006–2010) from participants’ self-reported regular medications, which were recorded by trained nurse interviewers and coded using a predefined scheme. Reported medications were mapped to their active ingredients and classified according to the Anatomical Therapeutic Chemical (ATC) classification system, as described previously[43]. Ambiguous entries (i.e., those assigned the “99999” unclassified medication category) and entries that could not be mapped to an ATC code were excluded. This process identified 41 antidepressants (ATC code N06A) and 1,711 other medications, grouped into 38 ATC third-level classes (codes: A01A, A02B, A06A, A07E, A10A, A10B, A11B, A11C, A12A, A12C, B01A, B03A, B03B, C01D, C01E, C03A, C03C, C05A, C07A, C08D, C10A, G02C, G03A, G03C, G03F, G04B, G04C, H02A, L04A, M01A, M02A, M04A, M05B, N02A, N02B, N02C, N03A, N05A).

### Definition of medication exposure

#### Antidepressant use (primary outcome)

Cases were participants who self-reported use of any antidepressant (ATC N06A). Controls were participants without a diagnosis of depression or depressive symptoms, who neither reported antidepressant use nor had a record of antidepressant prescription by a general practitioner (GP) in their linked primary care records. To minimise indication-related misclassification, participants reporting amitriptyline use without evidence of depression or depressive symptoms (*Supplementary Methods*) were excluded, given its frequent prescription for non-psychiatric indications such as chronic neuropathic pain and insomnia[44]. Following quality control, 3,399 individuals with self-reported use of 25 antidepressants and 2,920 protein measurements were included in the primary analysis.

We also defined antidepressant use for subclasses, namely SSRIs (ATC N06AB) and TCAs (ATC N06AA). Cases were participants reporting use of any SSRI or TCA, respectively, while controls were drawn from the primary control pool (i.e., participants without diagnosed depression or depressive symptoms and with no reported or prescribed antidepressant use). Additional outcomes were defined for individual antidepressants (e.g., amitriptyline, N06AA09). In these analyses, cases comprised participants reporting use of the target antidepressant, and controls were selected from the primary control pool. To account for concurrent antidepressant use, all other antidepressants (ATC 5^th^ level) were included as covariates, excluding the antidepressant under investigation.

#### Non-antidepressant medication use (secondary outcome)

Non-antidepressant medication use was defined for 38 classes (at the ATC 3^rd^ level), with cases defined as participants exposed to the medication class and controls as those not exposed. Sample sizes for these categories are provided in *Supplementary Figure 1*.

### Covariates

Covariates were selected on the basis of prior literature[33, 45] and on their potential to confound the associations between medication exposure and plasma protein levels. These included sociodemographic factors (age, sex); health and behavioural factors, including body mass index (BMI), current tobacco smoking (data field 1239) and alcohol intake frequency (data field 1558); as well as technical factors related to plasma protein measurement (batch, time between blood collection and protein measurement, and assessment centre) and the first 20 genetic principal components (PCs). To account for potential nonlinear and sex-specific age effects, additional age², age × sex and age² × sex terms[33] were included. Co-medication exposure, derived from all reported medications and classified at the ATC 2^nd^ level (53 groups; see *Supplementary Methods*), was also included as a covariate[46, 47].

To address (quasi-)complete separation arising from sparse covariates and to reduce computational complexity due to the large number of adjustment variables, covariates were screened before the PWAS using least absolute shrinkage and selection operator (LASSO) logistic regression[48, 49], implemented in the *glmnet* R package[50]. Ten-fold cross-validation was used to select the regularisation parameter[33], with model performance evaluated by the cross-validated area under the receiver operating characteristic curve (AUC)[51]. This penalised approach reduces overfitting by shrinking coefficients of weak or highly correlated predictors toward zero[48]. The resulting LASSO-selected covariates were included as adjustment variables in each PWAS model.

### Data pre-processing and quality control

To address case–control imbalance, controls were selected from the eligible control pool at a ratio of four controls per case[52, 53], prioritising participants with minimal missing proteomic data. Participants with more than 50% missing protein data and proteins with more than 50% missing values across participants were then excluded[45, 54]. For the primary analysis of antidepressant use, this filtering resulted in a final dataset comprising 2,920 proteins (GLIPR1, NPM1, and PCOLCE were excluded). Remaining missing values were imputed using the *k*-nearest neighbours algorithm (*impute* R package)[55], and normalized protein expression (NPX) values were rank-based inverse normal transformed before statistical analysis[33, 45, 56]. Missing data for current tobacco smoking and alcohol intake frequency were coded as “prefer not to answer” or “not available”. BMI and the first 20 genetic PCs were imputed using the mean of the observed values.

### Statistical analysis

#### Proteome-wide association analyses

Each PWAS was conducted using logistic regression (glm function in R), modelling medication exposure (antidepressants, SSRIs, TCAs, individual antidepressants or each non-antidepressant medication class) as the outcome and normalized plasma protein abundance as the predictor, adjusted for LASSO-selected covariates.

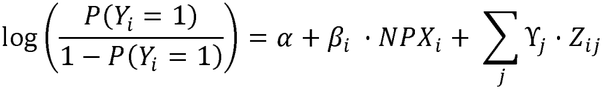

where *Y_i_* is the binary outcome of medication exposure, *NPX_i_* is the normalized protein expression level, *Z_ij_* are LASSO-selected covariates and α is the intercept. Statistical significance was defined using a Bonferroni-corrected threshold of 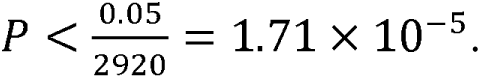

#### QIAGEN Ingenuity Pathway Analysis

Proteins significantly associated with medication exposure were further analysed using QIAGEN Ingenuity Pathway Analysis (IPA, QIAGEN, Hilden, Germany). The analyses were performed stepwise to characterise enriched biological pathways, regulatory molecules, and molecular interaction networks associated with antidepressant use, as well as those shared across other medication groups. First, lists of proteins significantly associated with antidepressant use, along with their corresponding *Z*-statistics and *P*-values from the antidepressant and non-antidepressant medication PWASs, were uploaded into the IPA client. To restrict pathway analysis to proteins significantly associated with each non-antidepressant medication class, the Bonferroni-corrected *P*-value threshold 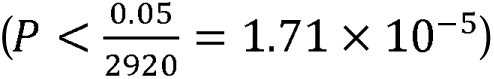 was applied in the IPA client. Second, IPA core analyses were performed independently and sequentially for each medication category. During each analysis, proteins were mapped to curated entities in the Ingenuity knowledge base, and enrichments of canonical pathways, biological functions, and molecular interaction networks were evaluated. Statistically significant enrichment was defined after adjustment for multiple hypothesis testing using the Benjamini–Hochberg (BH) procedure, as an adjusted *P*-value (BH *P*) ≤ 0.05. In addition, pathway activation or inhibition states were inferred using IPA’s activation *Z*-score (*Z*) algorithm, which integrates the direction and magnitude of protein-level changes to predict pathway activity. Absolute *Z*-scores ≥ 2 were considered to indicate significant predicted activation or inhibition. Third, core analysis outputs for antidepressants, including statistically significant pathways, predicted activation states, and network visualisations, were interpreted to characterise coordinated biological processes related to antidepressant exposure. Finally, core analysis outputs across all medication categories were subjected to IPA Comparison Analysis to identify shared and distinct enriched pathways, upstream regulators, and molecular networks across antidepressant and non-antidepressant medication groups. Enriched pathways or predicted activities were considered statistically significant if they met the criteria −*log*_10_(BH P) ≥ 1.26 and |*Z*| ≥ 2.

## Results

### Cohort characteristics

The primary PWAS comprised 16,995 individuals (aged 40–70 years, ∼52.5% female) from the UKB baseline assessment who had both quality-controlled proteomic data and self-reported medication data. The mean (s.d.) BMI was 27.8 (4.9); 1,275 (7.5%) participants reported smoking on most or all days, and 3,453 (20.3%) reported daily or almost daily alcohol consumption. Detailed demographic characteristics of the PWAS cohort, stratified by case–control status across medication categories, are presented in *Supplementary Table 1*.

### Plasma proteomic associations with antidepressant exposure

Plasma proteomic associations with antidepressant exposure are shown in *Figure 1* and *Supplementary Figures 2 and 3*, with full results in *Supplementary Tables 2–14*. In the primary PWAS (*Figure 1A*), 316 proteins (294 positively and 22 negatively) were significantly associated (*P* < 1.71 × 10⁻⁵) with self-reported antidepressant (ATC N06A) exposure. The strongest positive association was observed for CCER2 (OR = 1.40, 95% CI 1.34–1.46). Other positively associated proteins (in order of statistical significance) included LGALS3 (OR = 1.30, 95% CI 1.25–1.36), GPA33 (OR = 1.26, 95% CI 1.20–1.31), EPCAM (OR = 1.24, 95% CI 1.19–1.29), and CEACAM5 (OR = 1.24, 95% CI 1.19–1.30). The strongest negative associations were observed for ESM1 (OR = 0.85, 95% CI 0.81–0.89), MSTN (OR = 0.84, 95% CI 0.80–0.88), WFIKKN1 (OR = 0.86, 95% CI 0.82–0.90), LRRN1 (OR = 0.87, 95% CI 0.83–0.91), and WIF1 (OR = 0.88, 95% CI 0.84–0.92).

**Figure 1.**
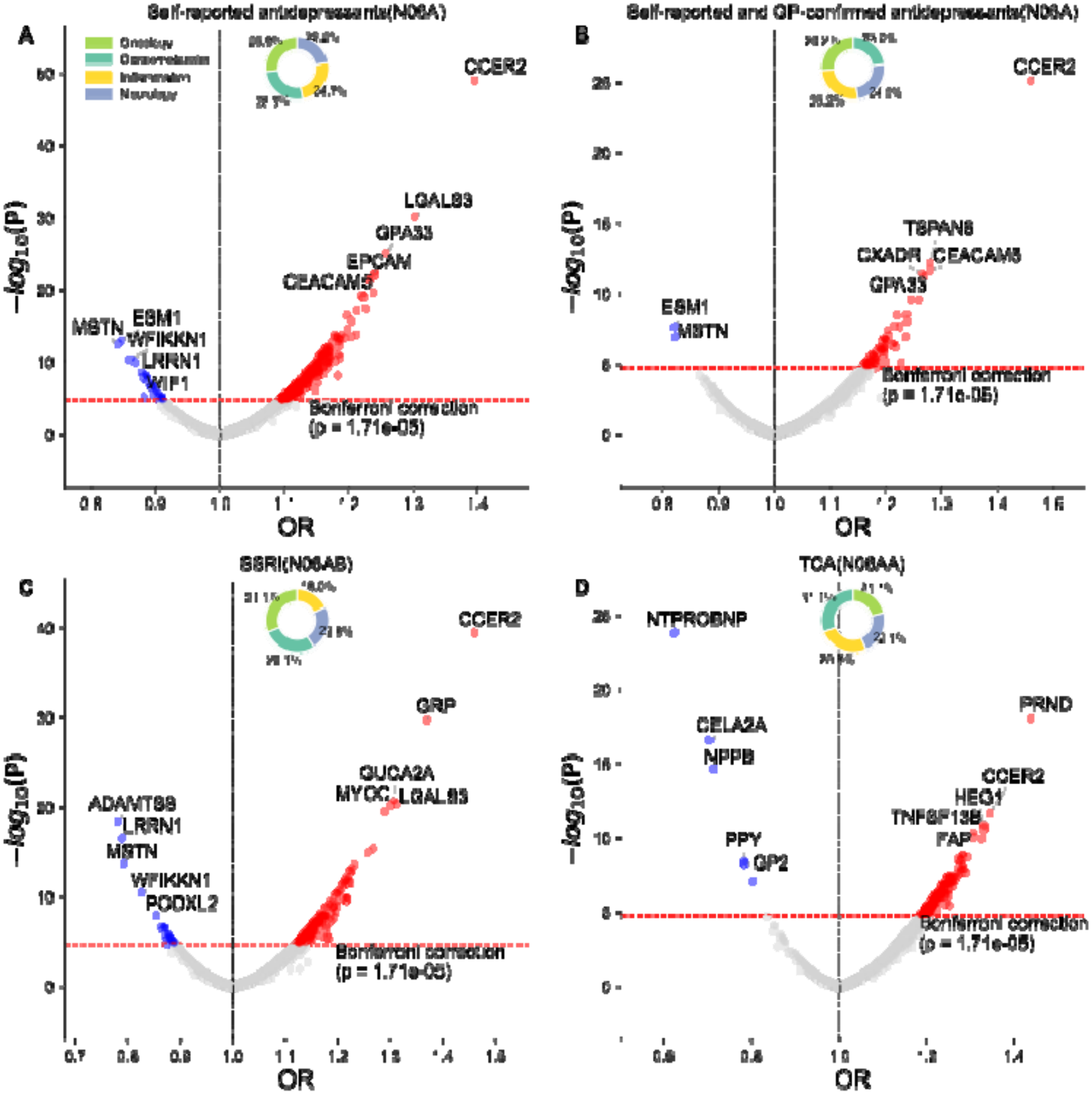
Volcano plots showing associations between plasma protein abundance and antidepressant exposure. Positive (red) and negative (blue) associations between plasma protein abundance and (**A**) self-reported antidepressant use, (**B**) self-reported and general practitioner (GP)-confirmed antidepressant use, (**C**) selective serotonin reuptake inhibitor (SSRI) use and (**D**) tricyclic antidepressant (TCA) use. The x-axis represents the odds ratio (OR), and the y-axis represents −log_10_(*P value*); the red dashed line indicates the Bonferroni-corrected significance threshold. Pie charts show the proportion of significant proteins from each of the four Olink panels (cardiometabolic, inflammation, neurology and oncology).

Protein associations with self-reported antidepressant use were highly concordant with those in the sub-cohort with both self-reported and GP-confirmed use (1,382 cases and 5,528 controls; *Figure 1B*; *r* = 0.82; *P* < 2.2 × 10⁻¹⁶; *Supplementary Figure 4*). All 61 proteins significant in the GP-confirmed sub-cohort were also significant in the self-reported PWAS (see *Supplementary Tables 2 and 3*). Analyses restricted to antidepressant subclasses revealed both shared and class-specific proteomic signatures. In the PWAS of SSRI (ATC N06AB) use (*Figure 1C*), CCER2 again emerged as the most strongly associated protein (OR = 1.46, 95% CI 1.38–1.55). Additional positively associated proteins included GRP (OR = 1.37, 95% CI 1.30–1.45), GUCA2A (OR = 1.31, 95% CI 1.24–1.38), LGALS3 (OR = 1.31, 95% CI 1.24–1.39) and MYOC (OR = 1.30, 95% CI 1.23–1.37), while the strongest negative associations were for ADAMTS8 (OR = 0.78, 95% CI 0.74–0.82), LRRN1 (OR = 0.79, 95% CI 0.75–0.83), MSTN (OR = 0.79, 95% CI 0.75–0.84), WFIKKN1 (OR = 0.83, 95% CI 0.78–0.87), and PODXL2 (OR = 0.85, 95% CI 0.81–0.90). The PWAS of TCA (ATC N06AA) use identified 190 significant proteins, a set partly distinct from the 167 identified for SSRIs (*Figure 1D*). PRND (OR = 1.44, 95% CI 1.33–1.56) showed the strongest positive association with TCA use, followed by CCER2 (OR = 1.34, 95% CI 1.24–1.46), HEG1 (OR = 1.33, 95% CI 1.22–1.45), TNFSF13B (OR = 1.33, 95% CI 1.22–1.45), and FAP (OR = 1.31, 95% CI 1.21–1.42). Negatively associated proteins in the TCA analysis included NT-proBNP (OR = 0.62, 95% CI 0.57–0.68), NPPB (OR = 0.71, 95% CI 0.66–0.78), CELA2A (OR = 0.70, 95% CI 0.65–0.76), PPY (OR = 0.78, 95% CI 0.72–0.85), and GP2 (OR = 0.78, 95% CI 0.72–0.85). While CCER2 was significantly associated with both SSRI and TCA use, several proteins identified in the TCA analysis were not observed in the SSRI-specific PWAS, suggesting partial divergence in proteomic signatures between these antidepressant classes.

Furthermore, PWASs of individual antidepressants (*Supplementary Figure 2*) identified GRP as the protein most strongly associated with citalopram use (OR = 1.43, 95% CI 1.31–1.55). PRND was significantly associated with amitriptyline use (OR = 1.44, 95% CI 1.30–1.59), and CCER2 was significantly associated with fluoxetine use (OR = 2.08, 95% CI 1.86–2.32).

### IPA canonical pathway enrichment of antidepressant-associated proteins

Pathway analysis of antidepressant-associated proteins revealed 25 canonical pathways that were significantly enriched (BH *P* ≤ 0.05) with a predicted activation state (|*Z*| ≥ 2; *Figure 2A*). All 25 were predicted to be activated (2.00 ≤ *Z ≤* 3.71), and none was predicted to be inhibited. The strongest enrichments were observed for regulation of insulin-like growth factor (IGF) transport and uptake by IGF-binding proteins (IGFBPs), post-translational protein phosphorylation, formation of fibrin clot, acute-phase response signalling, cell-surface interactions at the vascular wall, neutrophil degranulation, and neuroprotective role of THOP1 in Alzheimer’s disease. These canonical pathways can be broadly grouped into five functional themes: immune and inflammatory response, coagulation, metabolic and nutritional regulation, cell adhesion and junction signalling, and neuroprotection/general signalling. Details of the enriched canonical pathways are provided in *Supplementary Table 15*.

**Figure 2.**
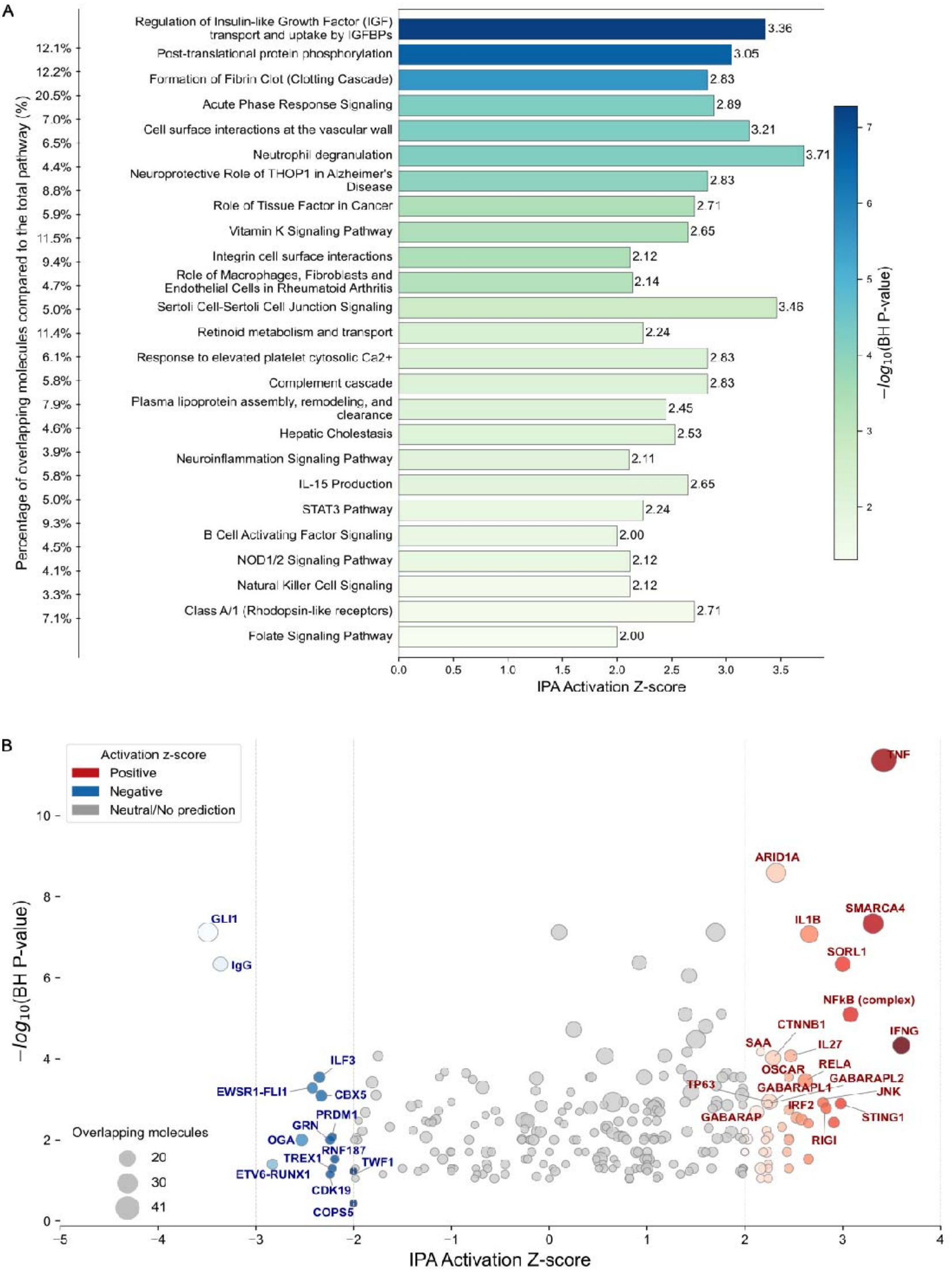
Pathways and regulators of proteins associated with antidepressant use. **A**. IPA canonical pathways enriched among proteins associated with antidepressant use. Bar colours represent −log₁₀ Benjamini–Hochberg (BH)-adjusted P values, with IPA activation Z-scores displayed beside each bar. The percentage of pathway molecules that overlap with antidepressant-associated proteins is shown on the left y-axis. **B**. Upstream regulators predicted to be activated (red) or inhibited (blue) and to drive the changes in proteins associated with antidepressant use. Bubble size represents the number of overlapping proteins supporting each regulator. The top 20 regulators with the strongest positive and negative activation Z-scores are labelled.

**Figure 3.**
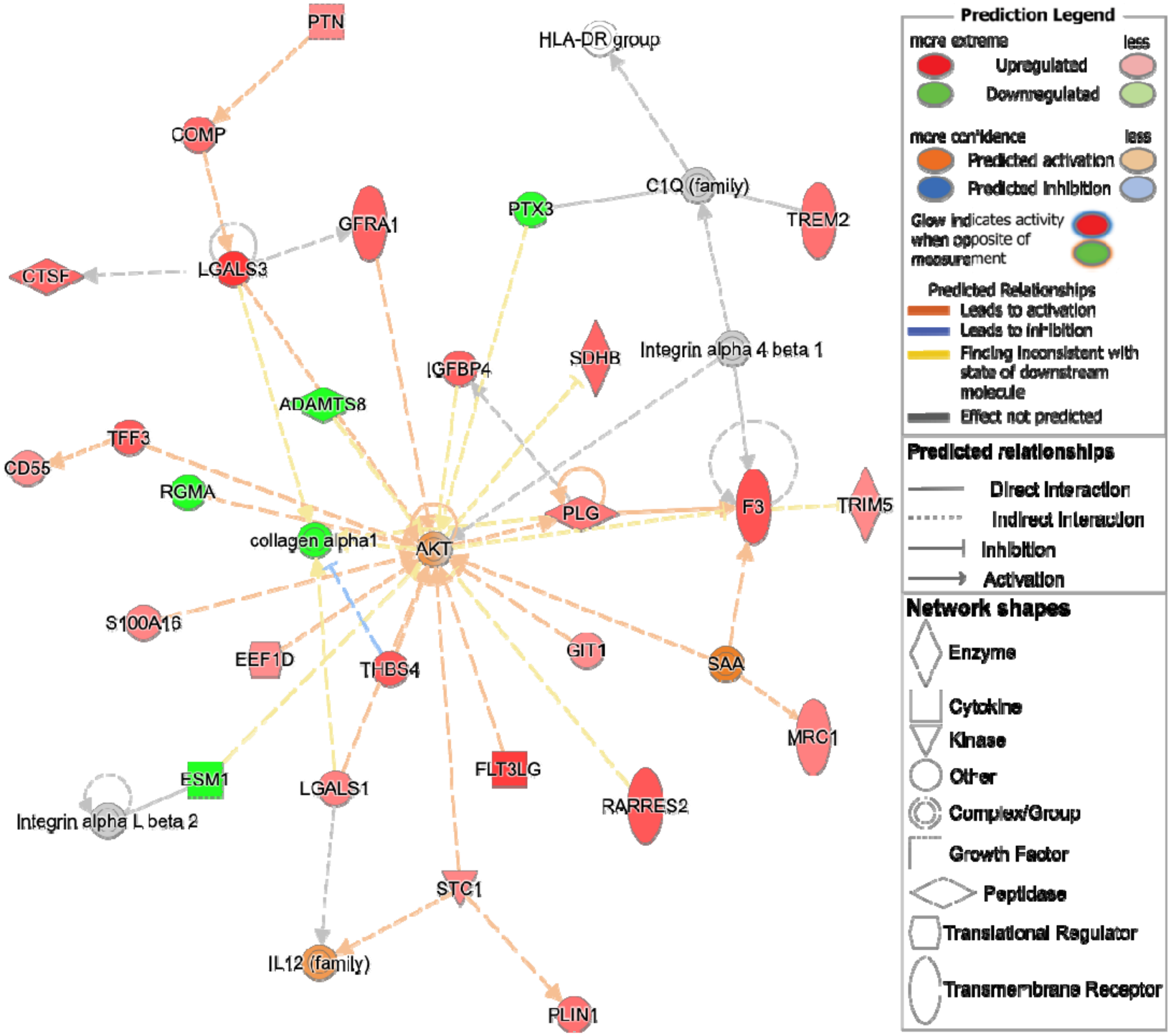
**Top-scoring IPA molecular interaction network of antidepressant-associated proteins (network score 41).**

Upstream regulator analysis identified regulators predicted to underlie the antidepressant-associated proteomic signature (*Figure 2B*). In total, 57 upstream regulators (46 predicted to be activated and 11 inhibited) met BH-adjusted significance and activation *Z*-score thresholds. Regulators predicted to be activated were dominated by immune and inflammatory cytokines, NF-κB-related signalling, and multiple transcriptional regulators, alongside growth-factor-related signals. The activated regulators comprised transcription regulators, immune and inflammatory cytokines, complexes (NF-κB and CG), groups (JNK, CSF and SAA), transporters/enzymes (SORL1, GABARAP and RIGI), a growth factor (IGF1) and other molecules (e.g., CDKN1A, MAVS and OSCAR), and were characterised by strong statistical significance and substantial molecular overlap. A smaller subset, mainly transcriptional and enzymatic regulators, showed predicted inhibition. The inhibited regulators included transcription regulators (GLI1, ILF3, CBX5 and PRDM1), the IgG complex, various enzymes/transporters (OGA, RNF187 and TREX1), fusion genes (*EWSR1-FLI1* and *ETV6-RUNX1*) and a growth factor (GRN). These findings suggest predominant activation of pro-inflammatory and NF-κB-related cascades alongside selective inhibition of certain developmental and stress-related modulators in the context of antidepressant-associated proteomic changes. Details of the upstream regulators are provided in *Supplementary Table 16*.

Molecular interaction network analyses identified highly connected networks integrating growth-factor signalling, immune regulation, vascular interactions, and protein processing pathways, with central hub nodes linking multiple enriched processes (*Figure 3* and *Supplementary Figure 5*). The top network (*Figure 3*) centres on AKT as the key hub, integrating signals related to neuroprotection, plasticity and immune modulation. It is connected to growth factors (PTN, IGFBP4), immune regulators (TREM2, MRC1, IL12 family, SAA, HLA-DR), adhesion/matrix components (integrins α4β1/αLβ2, collagen α1, THBS4, CD55) and haemostasis/complement elements (PLG, F3, C1Q family, PTX3). This structure suggests that AKT may act as a point of convergence for growth-factor, immune and vascular signals, consistent with effects of antidepressant use beyond monoaminergic systems. Details of the functional networks are provided in *Supplementary Table 17*.

### Proteomic overlap between antidepressant and other medication use

PWASs of non-antidepressant medication categories identified proteins significantly associated with the use of diverse pharmacological classes. Results are shown as volcano plots in *Supplementary Figure 6*, summarised in *Supplementary Figure 7* and provided in full in *Supplementary Tables 18–54*. Comparison of these results with the antidepressant PWAS revealed substantial overlap in plasma proteomic signatures (*Figure 4*). Across the PWASs of 37 non-antidepressant medication categories (G03F was excluded; see Methods), the greatest overlap was observed with blood glucose-lowering drugs excluding insulin (A10B: number of proteins (Np) = 161), drugs for peptic ulcer and gastro-oesophageal reflux disease (GORD; A02B: Np = 152), antigout preparations (M04A: Np = 146), diuretics (C03A: Np = 134, and C03C: Np = 130), and opioids (N02A: Np = 127). These shared protein associations followed distinct patterns: some medication classes exhibited effect directions consistent with those seen for antidepressants, whereas others showed opposite or null associations. For example (*Figure 5*), CCER2, which was positively associated with antidepressant use, was also positively associated with antipsychotics (N05A) but negatively associated with blood glucose-lowering drugs (A10B). Similarly, GPA33, EPCAM, TSPAN8, CXADR, GUCA2A, CXCL17, and SLC51B were strongly positively associated with antidepressant use but negatively associated with blood glucose-lowering drugs. LEG1, which was negatively associated with antidepressant use, was significantly associated with only one other medication class (urologicals, G04B). No protein overlap was observed between antidepressant exposure and drugs for constipation (A06A), agents for haemorrhoids and anal fissures (C05A), drugs used in benign prostatic hypertrophy (G04C), corticosteroids for systemic use (H02A) or antimigraine preparations (N02C). *Z*-statistics for the 316 antidepressant-associated proteins across the 19 medication classes with the largest overlap are shown in *Figure 5* and *Supplementary Figures 8–9*.

**Figure 4.**
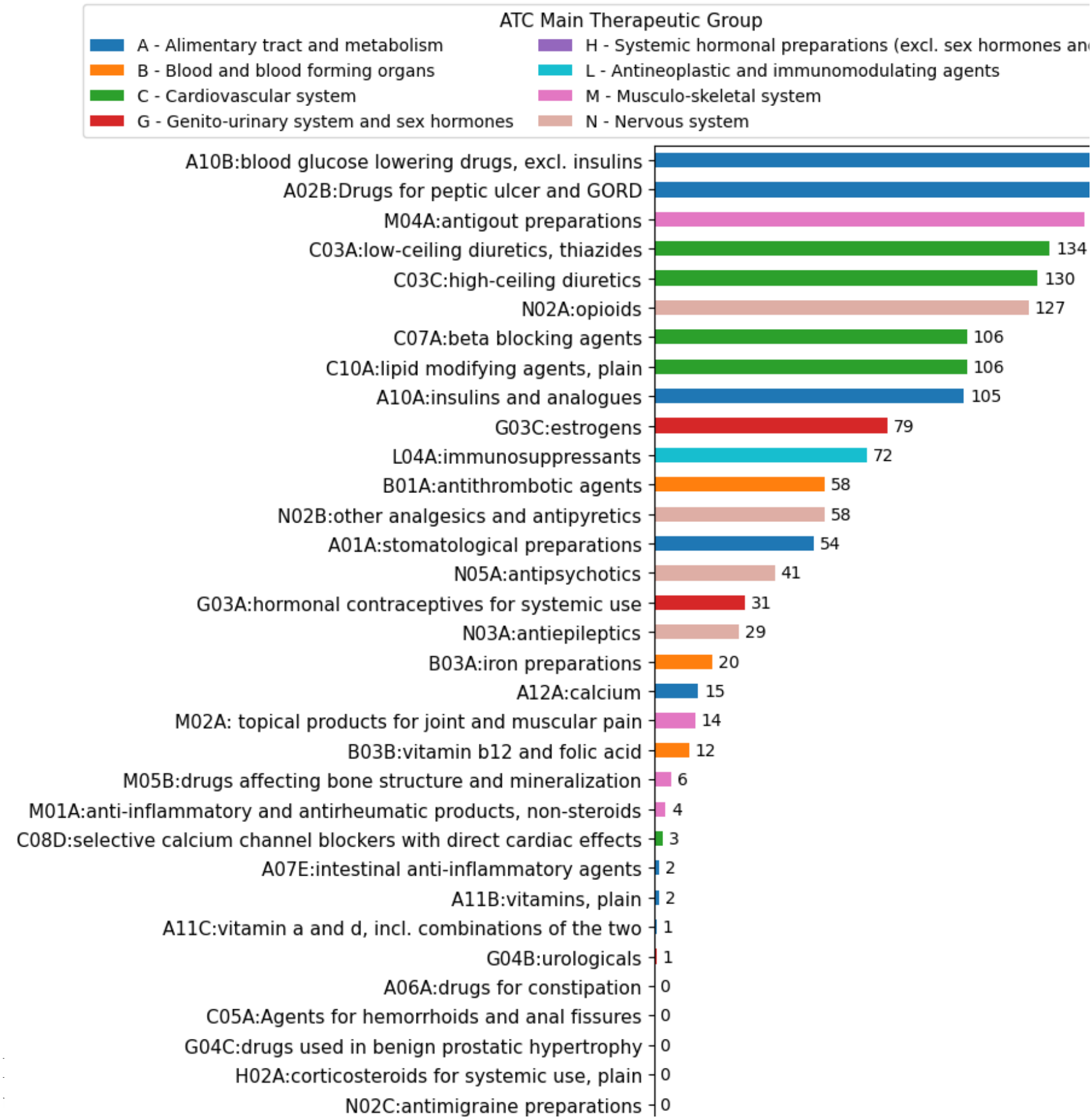
**Number of proteins significantly associated with both antidepressant use and use of each other medication category**

**Figure 5.**
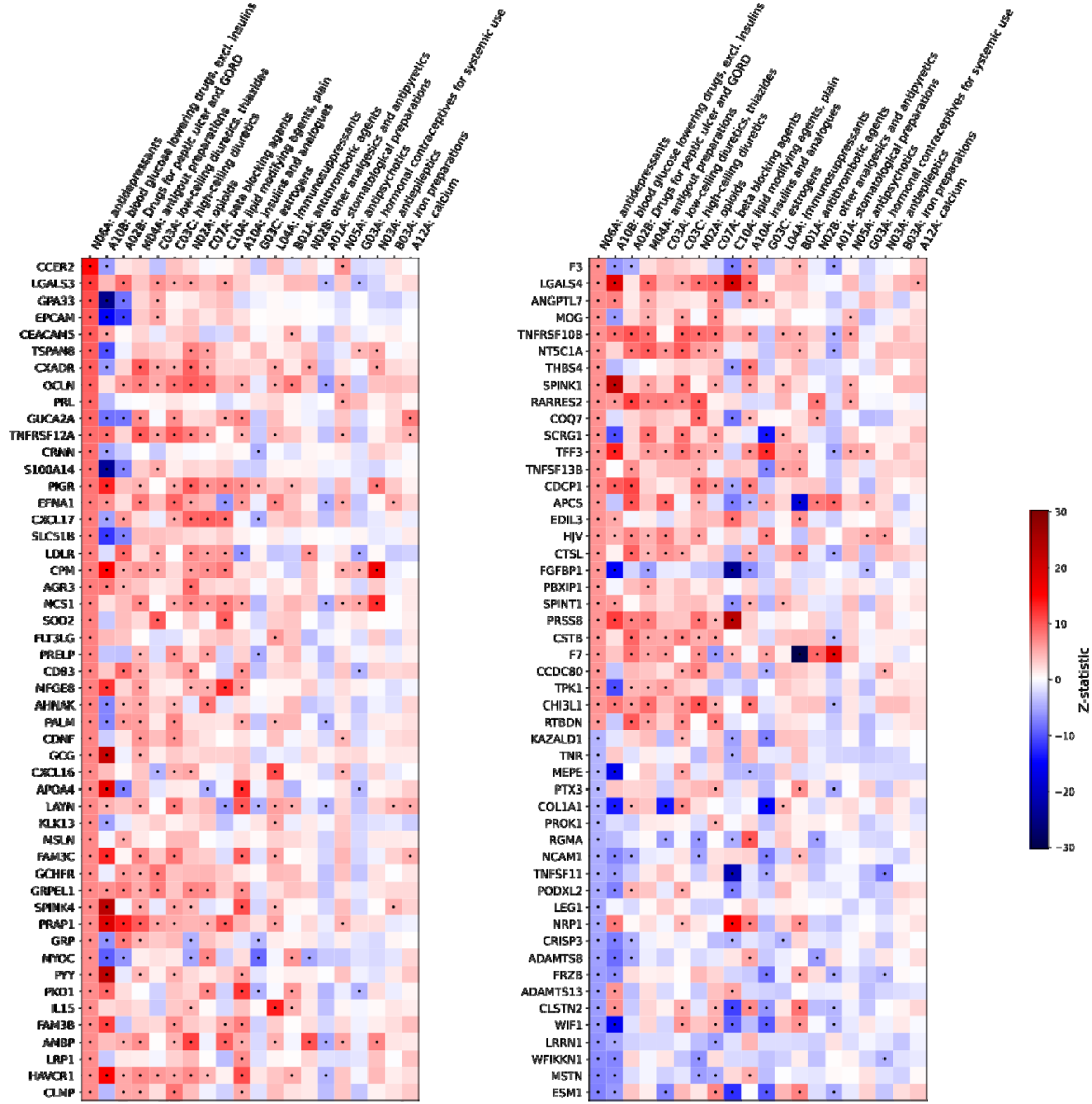
Heatmap comparing the Z-statistics of protein associations for antidepressants and other medication categories. The heatmap displays the *Z*-statistics of the 100 proteins most significantly associated with antidepressant use, compared across 19 non-antidepressant medication categories. The x-axis represents non-antidepressant medication categories, and the y-axis denotes proteins. Sequential red and blue colours represent the magnitude and direction of protein associations (*Z*-statistics) with each medication category. Dots within the heatmap cells indicate statistically significant associations (*p*< 1.71 × 10^−5^).

### Pathway enrichment of proteins with overlapping associations with antidepressant and other medication use

The canonical pathways enriched among proteins associated with both antidepressant use and exposure to other medication categories are shown in *Figure 6*. Neutrophil degranulation showed the greatest degree of overlap, being enriched among proteins associated with antidepressant use and with ten other medication categories. These included blood glucose-lowering drugs (A10B), drugs for peptic ulcer and GORD (A02B), antigout preparations (M04A), diuretics (C03A and C03C), opioids (N02A), β-blockers (C07A), insulins and analogues (A10A), stomatological preparations (A01A), and antiepileptics (N03A). These were followed by regulation of IGF transport and uptake by IGFBPs and post-translational protein phosphorylation, each of which overlapped with eight other medication categories. These included A02B, M04A, C03A, C03C, N02A, C07A, L04A and other analgesics and antipyretics (N02B). In contrast, some pathways were uniquely enriched among proteins associated with antidepressant use, with no overlap with other medication categories.

**Figure 6.**
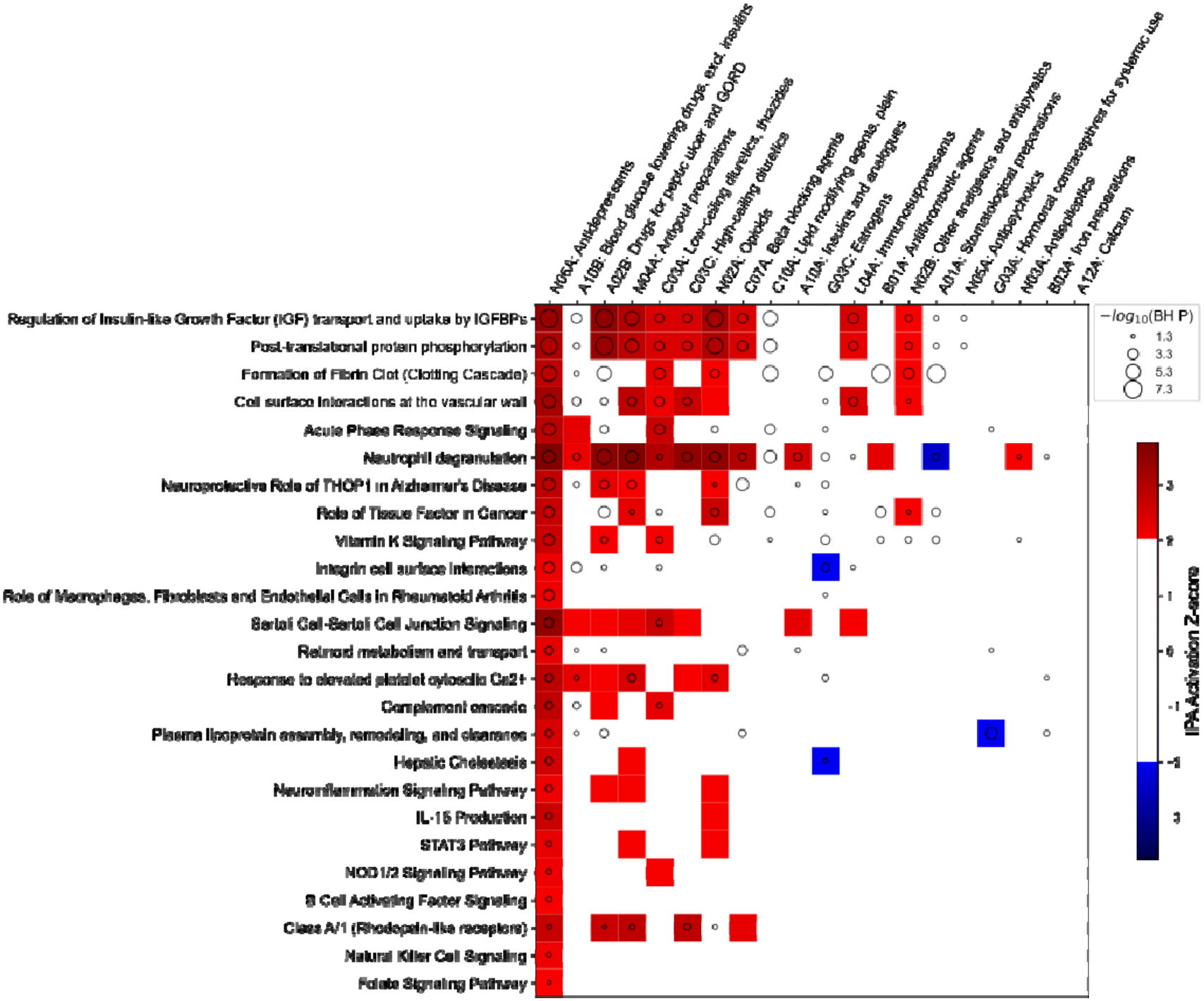
Heatmap of IPA canonical pathways enriched among antidepressant-associated proteins and their overlap with other medication categories. The heatmap shows canonical pathways predicted to be activated (red) or inhibited (blue) based on proteins significantly associated with antidepressant use and overlapping proteins linked to both antidepressants and other medication categories at the ATC third level. Enriched pathways were determined using the criteria −*log*_10_ (BH P) ≥ 1.26 and |*Z*-score| ≥ 2. The x-axis represents medication categories, and the y-axis denotes pathways. Colour intensity reflects the magnitude and direction of activation *Z*-scores, and circle size indicates the significance of the enrichment. White cells indicate pathways with |*Z*-scores| < 2 or pathways for which no valid activation analysis could be performed due to fewer than four analysis-ready molecules.

Specifically, within the regulation of IGF transport and uptake by IGFBPs pathway, proteins including IGFBP4, LGALS1, VWA1, CCN1, CKAP4, FSTL3, and PENK (*Supplementary Figure 10A*) were the most frequently observed across multiple drug classes. Similarly, the post-translational protein phosphorylation pathway showed recurrent overlap of IGFBP4, LGALS1, VWA1, CCN1, CKAP4, and PENK (*Supplementary Figure 10B*), while the formation of fibrin clot (clotting cascade) was enriched for shared proteins such as F10, F7, SERPIND1, and PROS1 (*Supplementary Figure 10C*). Proteins common to multiple medications in the cell-surface interactions at the vascular wall pathway included CD99L2, CXADR, TNFRSF10A, TNFRSF10B, COL1A1 and JAM2 (*Supplementary Figure 10D*), whereas the neutrophil degranulation pathway displayed frequent overlap of NPC2, CHI3L1, PIGR, PLAUR, BST2, CSTB, PSAP, NHLRC3, and ACAA1 (*Supplementary Figure 10E*).

The shared upstream regulators predicted from overlapping proteins associated with antidepressants and other medication categories are shown in *Figure 7*, while the complete set of predicted upstream regulators across all medication categories is provided in *Supplementary Table 55*. Inflammatory cytokines, including TNF, IFNG, and IL27, were predicted to be shared regulators across multiple drug classes. TNF, the top-ranked regulator for antidepressant-associated proteins, was also predicted to be activated for several other drug classes, such as drugs for peptic ulcer and GORD (A02B) and opioids (N02A), but predicted to be inhibited for others, such as estrogens (G03C). Similarly, the transcriptional regulator SMARCA4 and the trafficking protein SORL1 were predicted to be activated for multiple other medication categories. In addition, the transcriptional regulators GLI1, ILF3 and CBX5, the immune effector IgG, and the fusion gene product ETV6–RUNX1 were predicted to be inhibited for both antidepressants and other medication categories.

**Figure 7.**
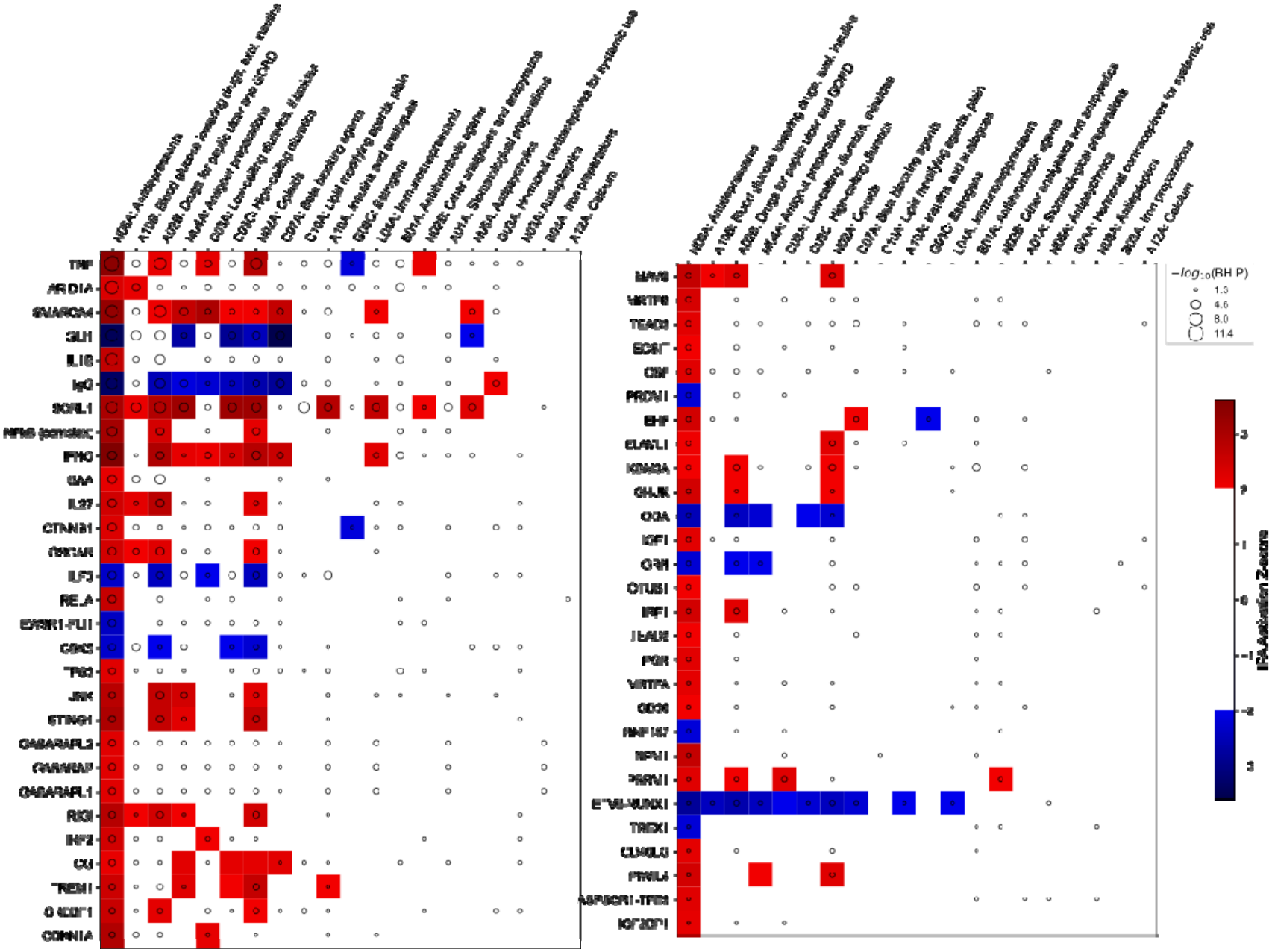
Heatmap of IPA upstream regulators predicted by antidepressant-associated proteins and their overlap with other medication categories. The heatmap shows IPA upstream regulators predicted to be activated (red) or inhibited (blue) based on proteins significantly associated with antidepressant use and overlapping proteins linked to both antidepressants and other medication categories at the ATC third level. Upstream regulators were determined using the criteria −*log*_10_(BH P) ≥ 1.26 and |*Z*-score| ≥ 2. The x-axis represents medication categories, and the y-axis denotes regulators. Colour intensity reflects the magnitude and direction of activation *Z*-scores, and circle size indicates the significance of the enrichment. White cells indicate upstream regulators with |*Z*-scores| < 2, or upstream regulators with fewer than four targets with an expected direction in the QIAGEN Knowledge Base or an absolute bias term greater than 0.5.

The top-scoring functional networks derived from proteins shared between antidepressant use and other medication categories are shown in *Figure 8* and *Supplementary Figures 11–14*. Whereas AKT was predicted to be activated in the antidepressant-associated network (*Figure 3*), it appeared as a key hub with more complex interactions within the functional networks related to other medication categories. Specifically, AKT was predicted to be inhibited in the networks of estrogens (G03C; *Figure 8A*), stomatological preparations (A01A; *Figure 8B*), and hormonal contraceptives for systemic use (G03A; *Supplementary Figure 14D*). In contrast, AKT was predicted to be activated in networks associated with drugs for peptic ulcer and GORD (A02B; *Figure 8C*) and immunosuppressants (L04A; *Figure 8D*). Additionally, several complexes and signalling groups, such as ERK1/2 and NF-κB, were predicted to be activated in antidepressant-associated functional networks (*Supplementary Figures 5C and 5D*) and networks related to immunosuppressants (L04A; *Figure 8D*) and antithrombotic agents (B01A; *Supplementary Figure 11A*). In contrast, these complexes were predicted to be inhibited in functional networks associated with estrogens (G03C; *Figure 8A*), stomatological preparations (A01A; *Figure 8B*), and hormonal contraceptives for systemic use (G03A; *Supplementary Figure 14D*).

**Figure 8.**
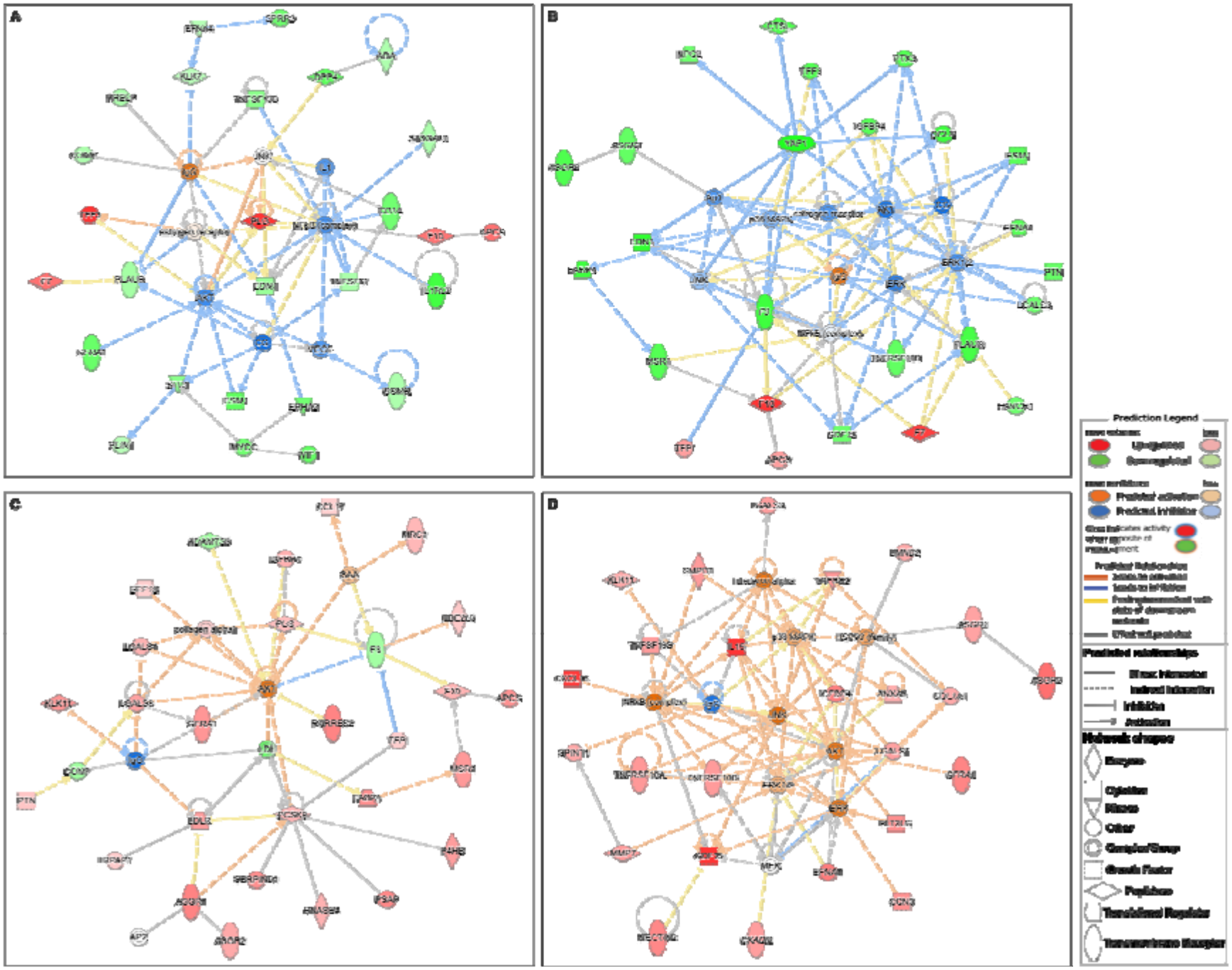
Molecular interaction networks from overlapping proteins between antidepressants (N06A) and other drug classes. Networks were generated from overlapping proteins using Z-statistics and P-values derived from the corresponding PWAS of (**A**) estrogens (G03C), (**B**) stomatological preparations (A01A), (**C**) drugs for peptic ulcer and GORD (A02B), and (**D**) immunosuppressants (L04A). IPA network scores for (A)–(D) are 60, 57, 55, and 54, respectively.

## Discussion

To our knowledge, this is the first comprehensive study to systematically characterise plasma proteomic signatures associated with antidepressant use in a population cohort. Using data on 2,920 circulating proteins measured in nearly 17,000 UK Biobank participants, we identified 316 proteins that were significantly associated with antidepressant use. By extending PWASs beyond antidepressants to 37 other medication classes, we identified overlapping protein profiles and shared biological signatures between antidepressants and other medicines, which allowed us to assess the specificity of the antidepressant-associated proteomic findings.

Functional enrichment analysis of proteins with overlapping associations with both antidepressant use and non-antidepressant medication use revealed a broad spectrum of enriched pathways, implicating immune-inflammatory, metabolic, vascular and haemostatic systems. These findings extend the application of PWAS to pharmacological exposures, providing a molecular window into how commonly used medications may influence systemic biology. Such insights could also be valuable for identifying candidate drugs with antidepressant properties.

Our primary PWAS identified 316 plasma proteins associated with antidepressant exposure. The strongest associations were observed for CCER2, LGALS3, GPA33, EPCAM, and CEACAM5 (higher plasma levels with antidepressant exposure), and ESM1, MSTN, WFIKKN1, LRRN1, and WIF1 (lower plasma levels with antidepressant exposure).

CCER2 plasma levels were consistently elevated with exposure to various antidepressant classes and individual drugs, including overall antidepressant use (N06A), SSRIs (N06AB), TCAs (N06AA), fluoxetine (N06AB03), and sertraline (N06AB06). The association appeared relatively specific to psychotropic medication use: among the other medication classes, only antipsychotic exposure (N05A) was associated with elevated CCER2 levels, whereas blood glucose-lowering drugs excluding insulin (A10B) were associated with lower levels, and no other class showed a significant association (*Figure 5*). *CCER2* has previously been proposed as a candidate susceptibility gene for moyamoya disease (a rare progressive cerebrovascular disease)[57]. According to the Human Protein Atlas (https://www.proteinatlas.org/), CCER2 is predicted to be a secreted protein with brain-enriched expression, but with uncertain interactions and poorly characterised function. Its plasma levels were elevated in people with bipolar disorder and schizophrenia diagnoses (both frequently treated with psychotropic medications) relative to healthy controls or other disease categories (protein levels in MDD are not displayed in this resource)[58]. LGALS3 (galectin-3) is an immune and inflammatory biomarker that is markedly upregulated in the central nervous system during neuroinflammatory states[59, 60]. It promotes microglial activation and stimulates the release of pro-inflammatory cytokines such as IL-1β, IL-6, and TNF-α, which are known to disrupt synaptic plasticity and neurotransmitter systems involved in mood regulation[61–63]. Galectin-3 also sustains inflammatory signalling through activation of Toll-like receptor 4, a pathway implicated in stress responses and depressive pathophysiology[64–67]. Clinically, elevated circulating galectin-3 levels have also been associated with greater depressive symptom severity[62, 68, 69]. Together, these findings may reflect an underlying inflammatory burden in individuals receiving antidepressant treatment and suggest that LGALS3 warrants further investigation as a candidate biomarker linking immune dysregulation to depression and its treatment. Of note, exposure to several other medication classes was also associated with increased LGALS3 levels (*Figure 5*), although stomatological preparations (A01A) and hormonal contraceptives (G03A) were associated with lower levels, perhaps underscoring a broader transdiagnostic and multi-treatment significance.

ESM1, MSTN and LRRN1, for which we found lower plasma levels in people exposed to antidepressants, have been implicated in depression through biomarker and proteomic studies. Elevated ESM1 (endocan) levels have previously been reported in patients with MDD or bipolar depression[70]. In patients with treatment-resistant MDD, serum myostatin (MSTN) levels have shown a significant increase after electroconvulsive therapy (ECT), and these changes correlate with improvement in depressive symptoms[71]. Previous studies identified LRRN1 as a potential biomarker for depression diagnosis[59] and suggested that higher levels of LRRN1 were associated with a decreased risk of depression[72]. These patterns may reflect lower baseline protein levels in certain depressive states or dynamic changes during effective treatment. Together, these findings suggest that ESM1, MSTN and LRRN1 could be explored as blood-based markers for monitoring treatment response in depression, which would require longitudinal validation.

Moreover, a previous proteomic study[72] identified a group of proteins associated with incident depression, including GDF15, IL1RN, PLAUR, TNF superfamily members, NEFL, LGALS9, and PRSS8. Consistent with that study, these proteins were also significantly associated with antidepressant exposure in our PWAS. Functionally, GDF15, IL1RN, PLAUR, and TNF superfamily proteins are involved in immune and inflammatory processes, whereas NEFL, LGALS9, and PRSS8 have been linked to neuroaxonal injury and neurodegenerative processes. Collectively, these results support possible roles for these proteins in immune dysregulation and neurodegenerative mechanisms implicated in the pathophysiology of depression and treatment response. Additionally, several other proteins positively (e.g., CDKN1A, GCHFR, NPY, SMPD1, ERBB3) or negatively (e.g., FRZB) associated with antidepressant use in our PWAS have previously been implicated in depression pathophysiology or antidepressant response and converge on key biological domains relevant to antidepressant action. For example, chronic TCA administration (e.g., imipramine) downregulates hippocampal *CDKN1A*/p21 expression, thereby promoting adult neurogenesis in the subgranular zone and potentially contributing to therapeutic efficacy in MDD[73]. GCHFR has been linked to antidepressant response through its regulation of tetrahydrobiopterin (BH₄), a critical cofactor for serotonin synthesis. Promoter variants in *GCHFR* influence treatment outcomes, with the TT haplotype associated with reduced response to fluoxetine compared with nortriptyline and decreased transcriptional activity, potentially limiting BH₄-dependent serotonergic neurotransmission and modulating antidepressant efficacy[74]. NPY has been implicated in depression and antidepressant response. The less active rs16147 (−399C) allele is linked to slower treatment response and greater amygdala reactivity in anxious depression[75]. Additionally, the Pro7 allele of preproNPY, associated with higher NPY levels, has been shown to protect against depression in population studies[76]. Post-mortem analyses have further revealed altered NPY expression in mood-related brain regions of patients with MDD, supporting its role in antidepressant mechanisms[77]. *SMPD1*, which encodes acid sphingomyelinase (ASM), may influence antidepressant response by regulating ceramide metabolism. Antidepressants such as amitriptyline and fluoxetine reduce ASM activity and ceramide levels, promoting neuronal growth and improving depressive behaviours in preclinical models[78]. The negative association between plasma FRZB levels and antidepressant use observed in this study aligns with previous findings showing that three *FRZB* single-nucleotide polymorphisms (SNPs) are linked to early antidepressant response, and that chronic (but not subchronic) treatment with fluoxetine or imipramine suppresses hippocampal sFRP3 expression[79].

Proteins significantly associated with antidepressant use in our PWAS were enriched in biological pathways previously implicated in depression pathophysiology or antidepressant response. Notably, pathways related to metabolic and neurotrophic signalling, including IGF transport and uptake by IGFBPs and post-translational protein phosphorylation, suggest possible involvement of the IGF system. Prior evidence indicates that IGF signalling is dysregulated in MDD, although the direction of peripheral IGF-1 changes is inconsistent[80–84]. Antidepressant treatment has been shown to enhance IGF signalling and promote neuroplasticity[85, 86]. Preclinical studies further demonstrate that IGF-1 exerts antidepressant-like effects via the PI3K/Akt/FoxO3a pathway in stress models[87]. In humans, serum IGF-1 is often elevated in untreated patients with MDD, potentially as a compensatory response, with mixed changes reported after antidepressant treatment[82, 88]. In addition, phosphorylation of IGFBPs, which regulates IGF affinity, may also contribute to these effects, as hyperphosphorylated IGFBP-1 has been linked to stress and mood disorders[89]. These enrichments raise the possibility that antidepressant use modulates IGF signalling, which could contribute to therapeutic efficacy, particularly in treatment-resistant depression, in which IGF-1 levels predict outcomes[90]. The enrichment of inflammation-related pathways (acute-phase response signalling, neutrophil degranulation, IL-15 production, STAT3 pathway and NOD1/2 signalling) among antidepressant-associated proteins supports the concept that immune and inflammatory mechanisms are intrinsic to the pathophysiology of depression[91, 92] and related to antidepressant action[93]. Systemic inflammation and immune activation have been consistently observed in MDD, at least in a subgroup of patients[94, 95]. The involvement of IL-15 production and NOD1/2 signalling suggests engagement of cytokine-driven and pattern-recognition receptor pathways, which can influence mood-related circuits through both peripheral and central immune mechanisms[96, 97]. STAT3 signalling, a key downstream mediator of cytokine receptors, provides a mechanistic bridge between inflammatory stimuli and transcriptional programmes affecting neuroplasticity, stress responsiveness, and monoaminergic systems[98]. Neuroinflammation signalling, also enriched in our analysis, further links peripheral immune activation with central nervous system effects, including microglial activation and altered neurotransmission[99].

Together, the marked enrichment of inflammation- and immune-related pathways is consistent with evidence that immune dysregulation contributes to depression pathophysiology. These results suggest that antidepressants may act not only through classical neurotransmitter modulation but also by modulating systemic inflammatory, neurotrophic and coagulation pathways. Such multi-level effects may contribute to interindividual differences in treatment response and highlight potential targets for precision therapeutics in depression.

Furthermore, the identification of AKT, NF-κB, IFNG, ERK1/2, and CDKN1A as key hubs in the IPA network analysis points to links between inflammatory signalling and neuroplasticity mechanisms in depression and antidepressant action. AKT and ERK1/2 are central to antidepressant-induced synaptic plasticity and neuronal survival[100, 101], while NF-κB and IFNG represent core inflammatory pathways repeatedly implicated in depressive pathology and treatment resistance[102, 103]. Evidence that antidepressants suppress NF-κB activity and modulate cytokine signalling suggests an immunoregulatory component of their therapeutic effects[104, 105]. CDKN1A, a downstream effector of stress- and cytokine-activated pathways, may reflect cellular adaptation to chronic inflammatory stress, with potential implications for neurogenesis and glial function[106]. Together, these hubs suggest that antidepressant use is associated with coordinated modulation of immune-inflammatory processes and intracellular survival pathways.

Several pathways enriched among proteins associated with antidepressant use (N06A) were also enriched among proteins shared with other medication categories. IGF transport and uptake by IGFBPs and post-translational protein phosphorylation were enriched in the overlaps with drugs for peptic ulcer and GORD (A02B), antigout preparations (M04A), diuretics (C03A and C03C), opioids (N02A), β-blockers (C07A), immunosuppressants (L04A), and other analgesics and antipyretics (N02B). Neutrophil degranulation was the most widely shared pathway, occurring in six of these overlaps (A02B, M04A, C03A, C03C, N02A, and C07A) and in overlaps with non-insulin glucose-lowering drugs (A10B), insulins and analogues (A10A), stomatological preparations (A01A), and antiepileptics (N03A). The enrichment of neutrophil degranulation is broadly consistent with reported effects of non-insulin glucose-lowering drugs (A10B) on neutrophil-related pathways[107] and of opioids on innate immune cell function[108, 109]. Both diuretic overlaps also showed enrichment of cell-surface interactions at the vascular wall, consistent with reported vascular effects of diuretics[110]. These shared enrichments suggest that some antidepressant-associated proteomic pathways may reflect broader pharmacological effects, or shared comorbidities and indications (e.g., pain and cardiometabolic disease), rather than processes specific to antidepressants. Additionally, multiple pathways, such as Role of Macrophages, Fibroblasts and Endothelial Cells in Rheumatoid Arthritis, Retinoid Metabolism and Transport, and B Cell Activating Factor (BAFF) Signalling, were uniquely enriched among antidepressant-associated proteins. These findings are supported by evidence of shared immune mechanisms between rheumatoid arthritis and depression[111], altered retinoid homeostasis in MDD[112], modulation of retinoic acid metabolism by fluoxetine[113], and increased circulating BAFF and TNF during early antidepressant treatment[114].

A key strength of this study is the contemporaneous assessment of medication use and blood sampling. Participants reported medications that they were regularly taking at the time of sample collection, enabling the detection of signals related to current rather than past medication use. By adjusting for co-medications, we reduced potential confounding by concurrent therapies. The large sample size and high-throughput proteomic profiling provided statistical power to detect modest associations across diverse drug categories.

Nevertheless, several limitations should be considered. The cross-sectional design precludes causal inference, and despite adjustment for key covariates, residual confounding by unmeasured lifestyle factors cannot be excluded. The self-reported medication data do not include information on duration, dose, response or adverse effects; therefore, we could not examine associations of proteins with treatment response or dose. Importantly, because controls were participants without depression, the observed associations cannot distinguish pharmacological effects of antidepressants from those of the underlying disorder or other indications (confounding by indication). Our findings also require replication in an independent cohort. Moreover, the proteomic platform used captures only a subset of circulating proteins, and tissue-specific or low-abundance targets may have gone undetected.

In summary, this study provides a large-scale map of the plasma proteomic associations of antidepressant and non-antidepressant medication use. The results suggest that proteomic data can capture molecular signatures of pharmacological exposures, offering insights into drug mechanisms, potential off-target effects and candidate biomarkers. Future longitudinal and interventional studies integrating proteomic, genomic, and pharmacokinetic data will be needed to disentangle causal pathways and advance the application of proteomics in clinical pharmacology and systems medicine.

## Data availability

This study used data from the UK Biobank, which are available to approved researchers through the UK Biobank Research Analysis Platform (UKB-RAP) under application number 70215. Full summary statistics for all PWASs are provided in *Supplementary Tables 2–14 and 18–54*.

## Code availability

Cleaned Jupyter notebooks containing the analysis scripts are available from the corresponding author upon reasonable request.

## Author contributions

All authors contributed to the conception and design of this study. All authors contributed to the interpretation of data and findings. P.P. performed the statistical analysis. All authors reviewed and critically revised the manuscript for important intellectual content and approved the final version. All authors had full access to the study data and accept final responsibility for the decision to submit the study for publication.

## Data Availability

The summary data generated in this study are available from the corresponding author upon reasonable request. Individual-level data can be accessed through a formal application to the UK Biobank.

## Acknowledgements

The authors gratefully acknowledge the participants and investigators of the UK Biobank programme who made this work possible (Resource Application Number 70215).

