## Supplementary Figures for "Plasma protein signatures of antidepressant use and their overlap with other medications in the UK Biobank"

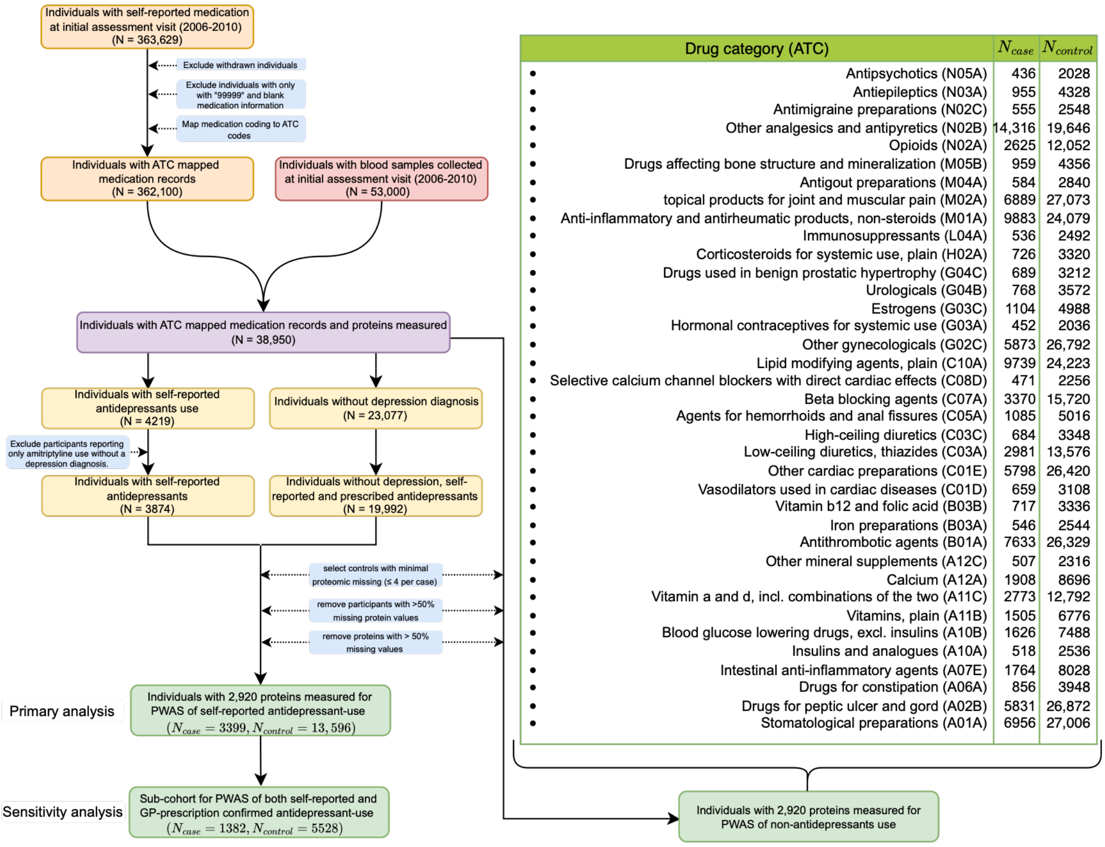



| Drug category (ATC) | $N_{case}$ | $N_{control}$ |
| --- | --- | --- |
| Antipsychotics (N05A) | 436 | 2028 |
| Antiepileptics (N03A) | 955 | 4328 |
| Antimigraine preparations (N02C) | 555 | 2548 |
| Other analgesics and antipyretics (N02B) | 14,316 | 19,646 |
| Opioids (N02A) | 2625 | 12,052 |
| Drugs affecting bone structure and mineralization (M05B) | 959 | 4356 |
| Antigout preparations (M04A) | 584 | 2840 |
| topical products for joint and muscular pain (M02A) | 6889 | 27,073 |
| Anti-inflammatory and antirheumatic products, non-steroids (M01A) | 9883 | 24,079 |
| Immunosuppressants (L04A) | 536 | 2492 |
| Corticosteroids for systemic use, plain (H02A) | 726 | 3320 |
| Drugs used in benign prostatic hypertrophy (G04C) | 689 | 3212 |
| Urologicals (G04B) | 768 | 3572 |
| Estrogens (G03C) | 1104 | 4988 |
| Hormonal contraceptives for systemic use (G03A) | 452 | 2036 |
| Other gynecologicals (G02C) | 5873 | 26,792 |
| Lipid modifying agents, plain (C10A) | 9739 | 24,223 |
| Selective calcium channel blockers with direct cardiac effects (C08D) | 471 | 2256 |
| Beta blocking agents (C07A) | 3370 | 15,720 |
| Agents for hemorrhoids and anal fissures (C05A) | 1085 | 5016 |
| High-ceiling diuretics (C03C) | 684 | 3348 |
| Low-ceiling diuretics, thiazides (C03A) | 2981 | 13,576 |
| Other cardiac preparations (C01E) | 5798 | 26,420 |
| Vasodilators used in cardiac diseases (C01D) | 659 | 3108 |
| Vitamin b12 and folic acid (B03B) | 717 | 3336 |
| Iron preparations (B03A) | 546 | 2544 |
| Antithrombotic agents (B01A) | 7633 | 26,329 |
| Other mineral supplements (A12C) | 507 | 2316 |
| Calcium (A12A) | 1908 | 8696 |
| Vitamin a and d, incl. combinations of the two (A11C) | 2773 | 12,792 |
| Vitamins, plain (A11B) | 1505 | 6776 |
| Blood glucose lowering drugs, excl. insulins (A10B) | 1626 | 7488 |
| Insulins and analogues (A10A) | 518 | 2536 |
| Intestinal anti-inflammatory agents (A07E) | 1764 | 8028 |
| Drugs for constipation (A06A) | 856 | 3948 |
| Drugs for peptic ulcer and gord (A02B) | 5831 | 26,872 |
| Stomatological preparations (A01A) | 6956 | 27,006 |

**Supplementary Figure 1 Flowchart of inclusion and exclusion for the cohort construction**

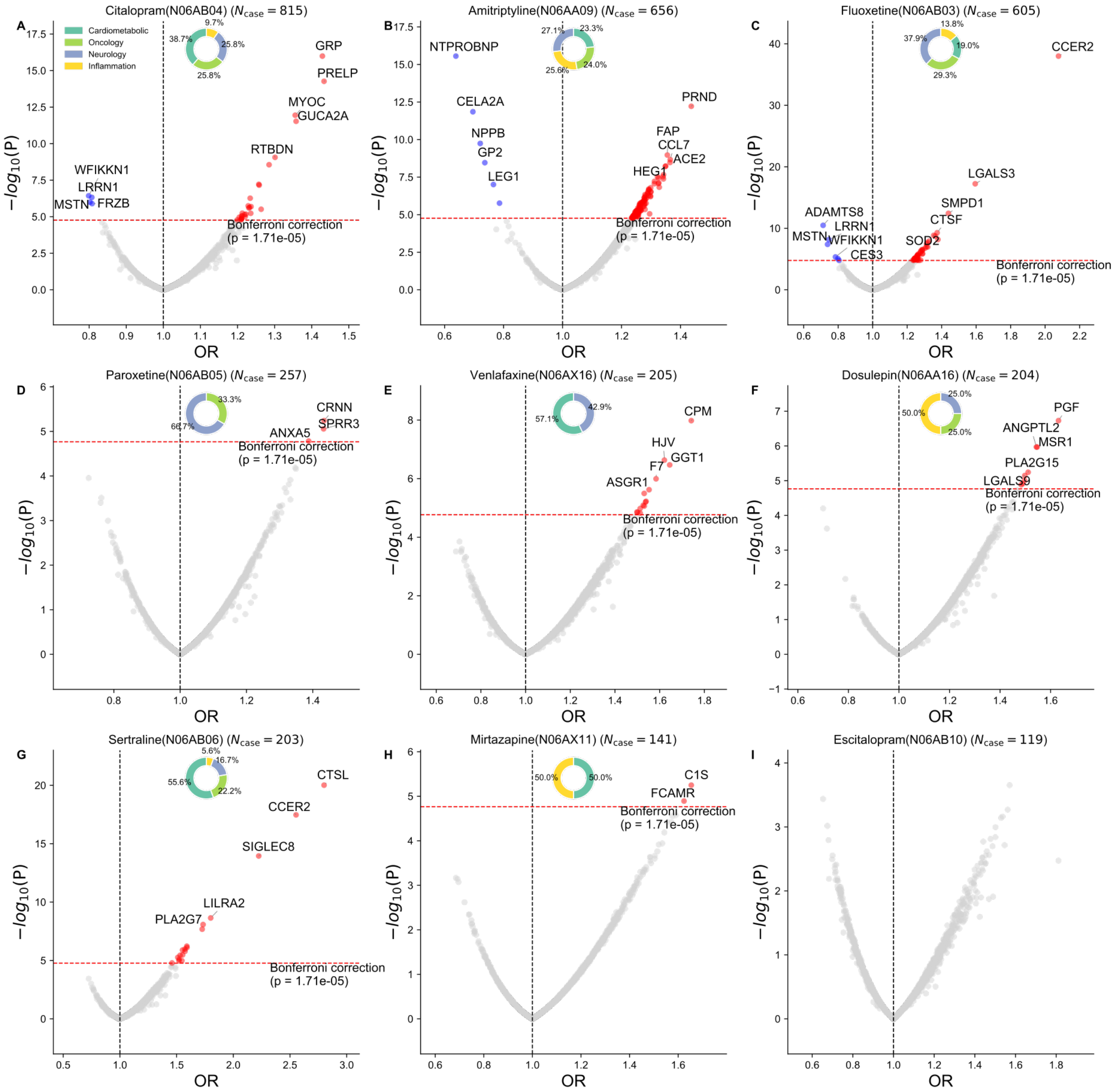


**Supplementary Figure 2 Volcano plots showing associations between plasma protein abundance and individual antidepressant exposure**

**A-I**. Associations with the following antidepressants: Citalopram (N06AB04), Amitriptyline (N06AA09), Fluoxetine (N06AB03), Paroxetine (N06AB05), Venlafaxine (N06AX16), Dosulepin (N06AA16), Sertraline (N06AB06), Mirtazapine (N06AX11), and Escitalopram (N06AB10).

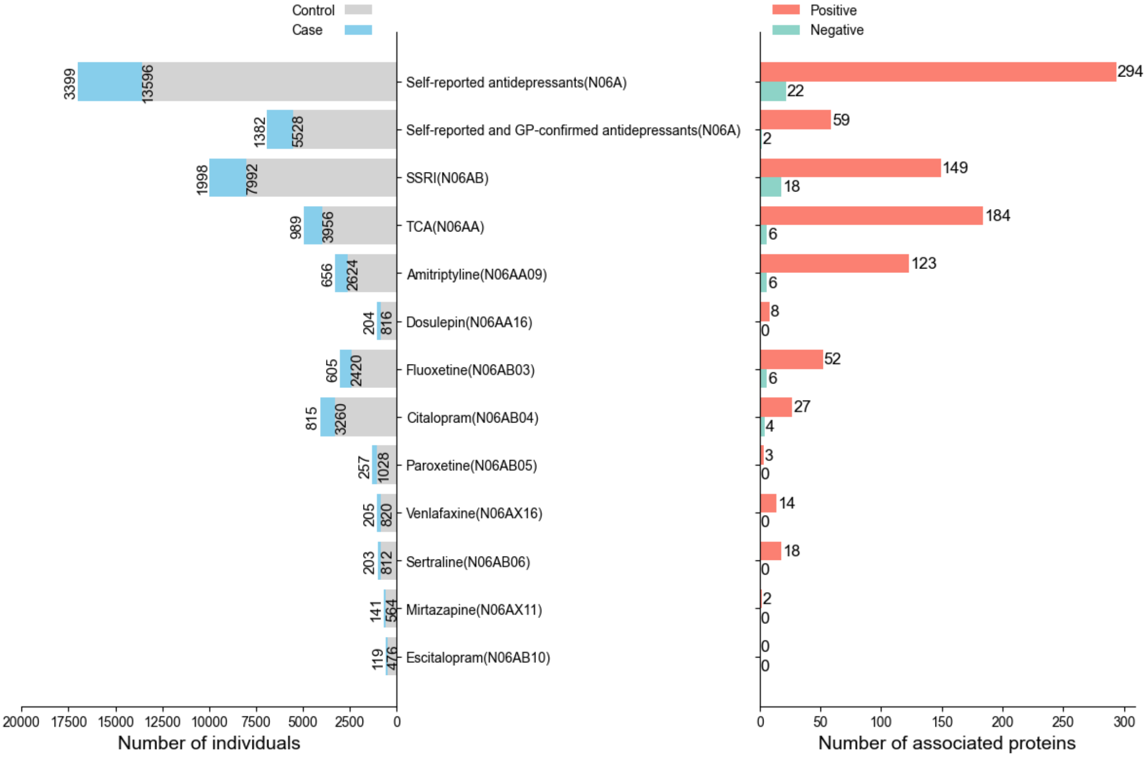


**Supplementary Figure 3 Summary of self-reported antidepressants exposure PWASs**
The horizontal bar plots on the right display the number of proteins significantly associated with each antidepressant category or individual antidepressant after Bonferroni correction. The counts of cases and controls for each category are shown on the left.

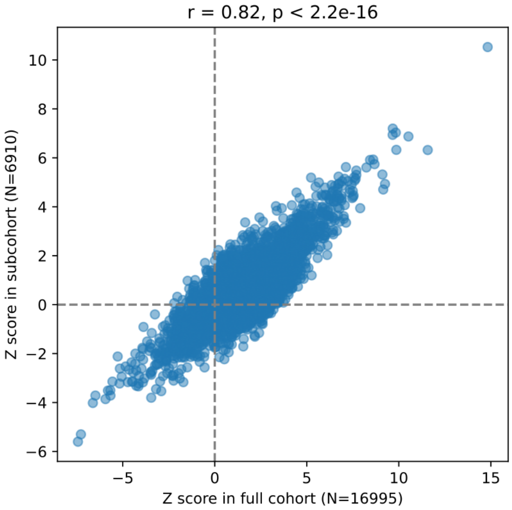


**Supplementary Figure** 4 **Correlations of protein associations of self-reported antidepressants exposure with that of self-reported and GP-confirmed antidepressants exposure.**

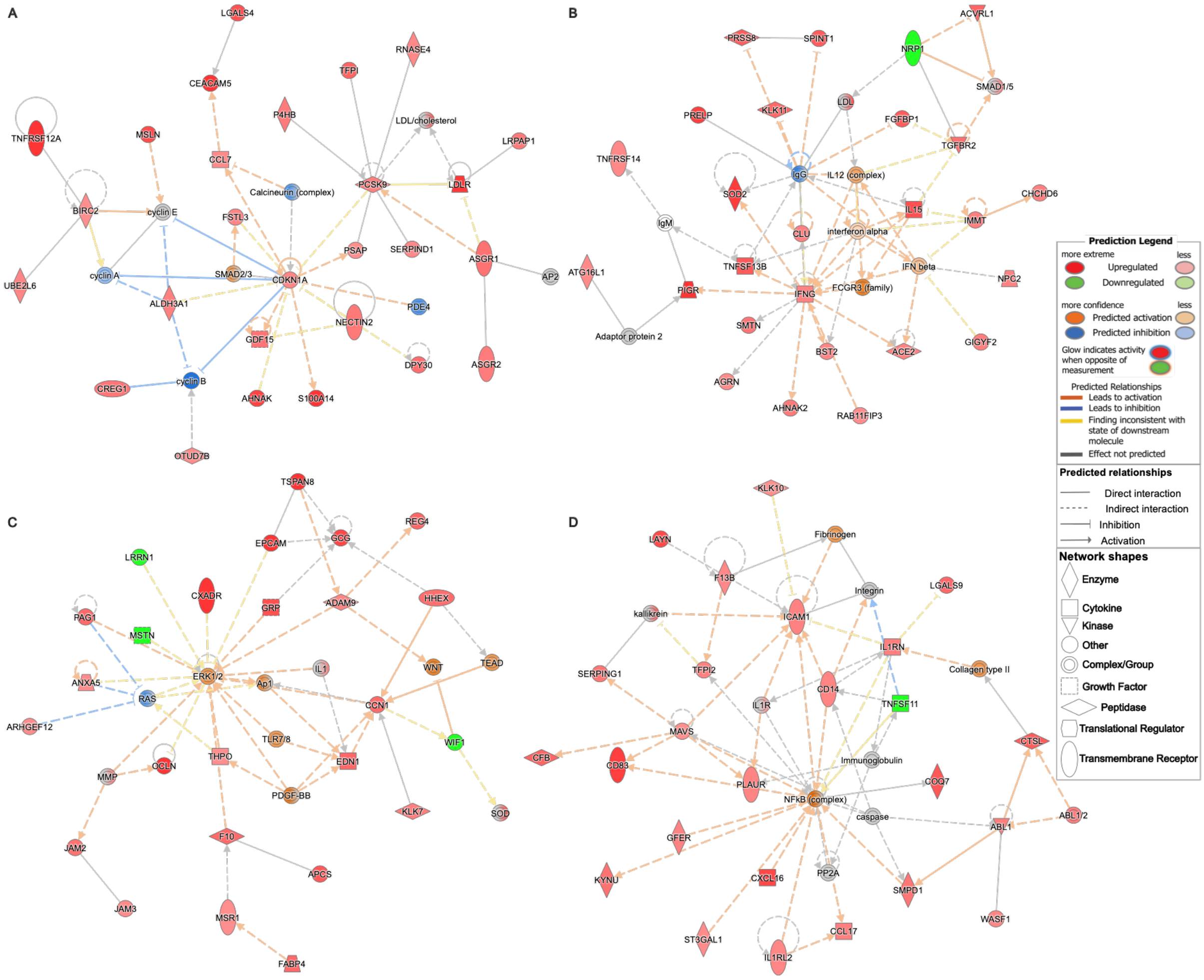


**Supplementary Figure 5 Molecular interaction networks from antidepressants (N06A) associated proteins.** Four top networks were generated from antidepressants associated proteins using Z-statistics and P-values derived from the corresponding PWAS of antidepressants. IPA network scores for (A)–(D) are 41, 38, 36 and 36, respectively.

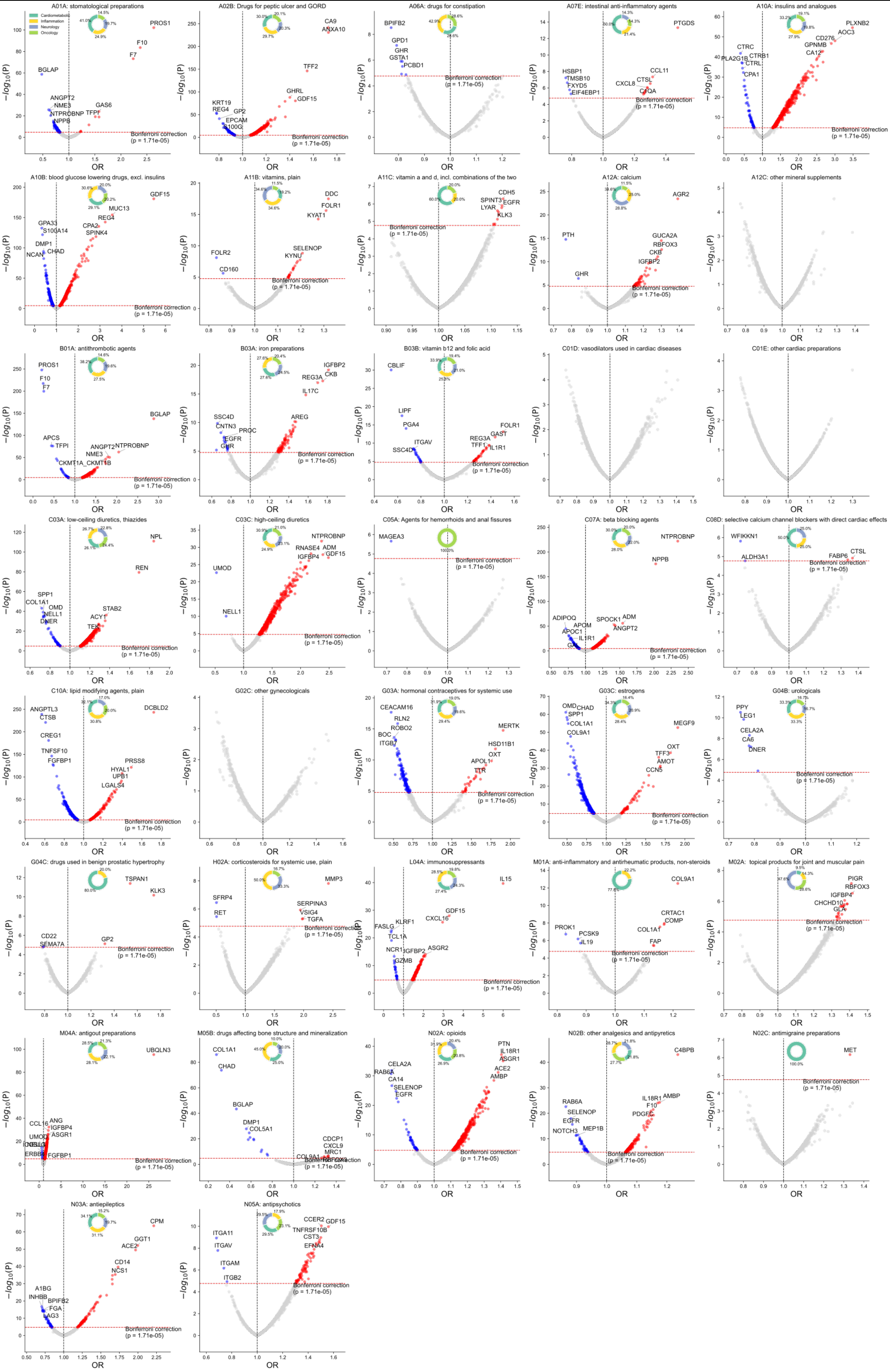


**Supplementary Figure 6 Volcano plots showing associations between plasma protein abundance and non-antidepressant medications exposure**

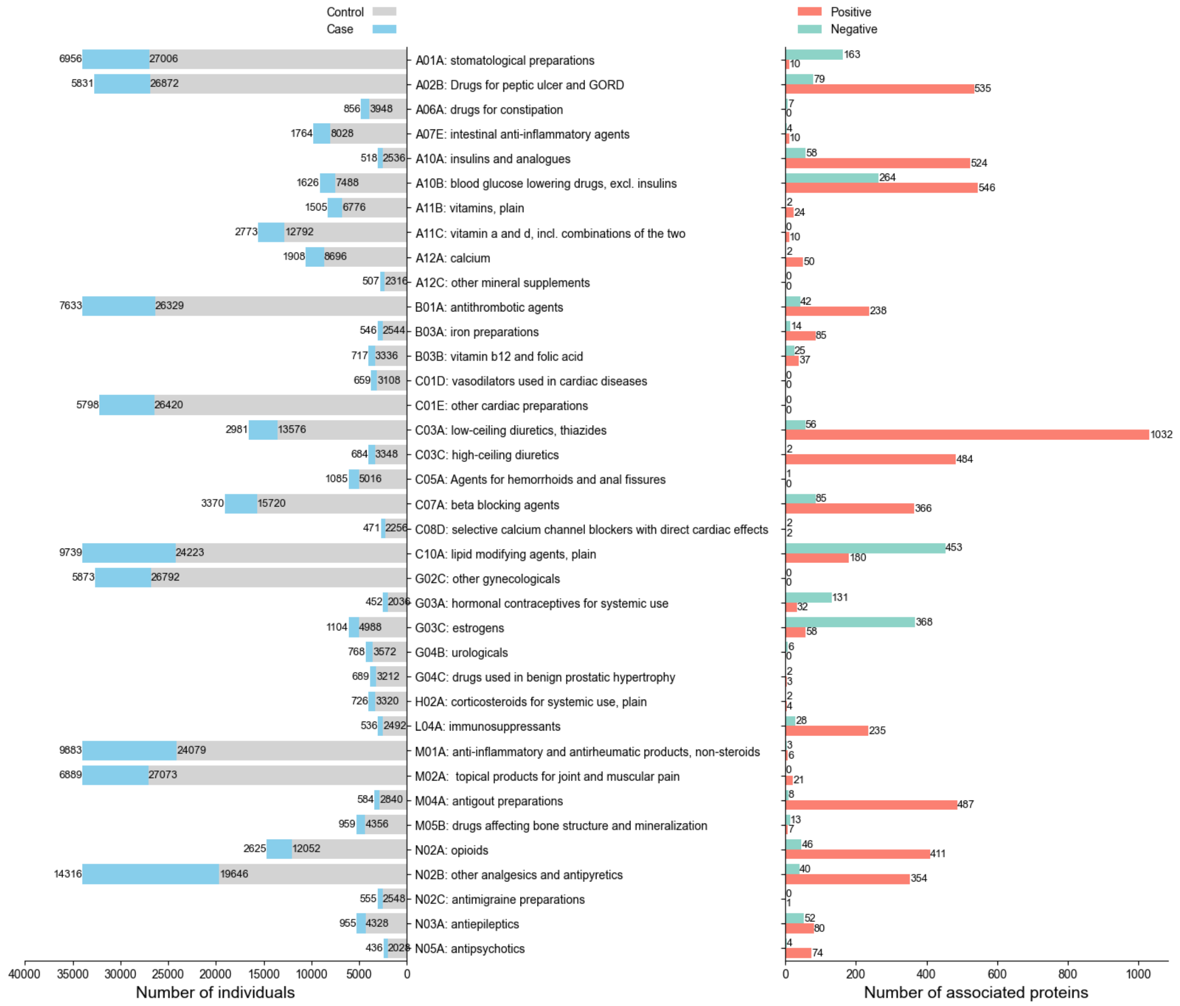


**Supplementary Figure 7 Summary of self-reported non-antidepressants exposure PWASs**
The horizontal bar plots on the right display the number of proteins significantly associated with each non-antidepressant category after Bonferroni correction. The counts of cases and controls for each category are shown on the left.

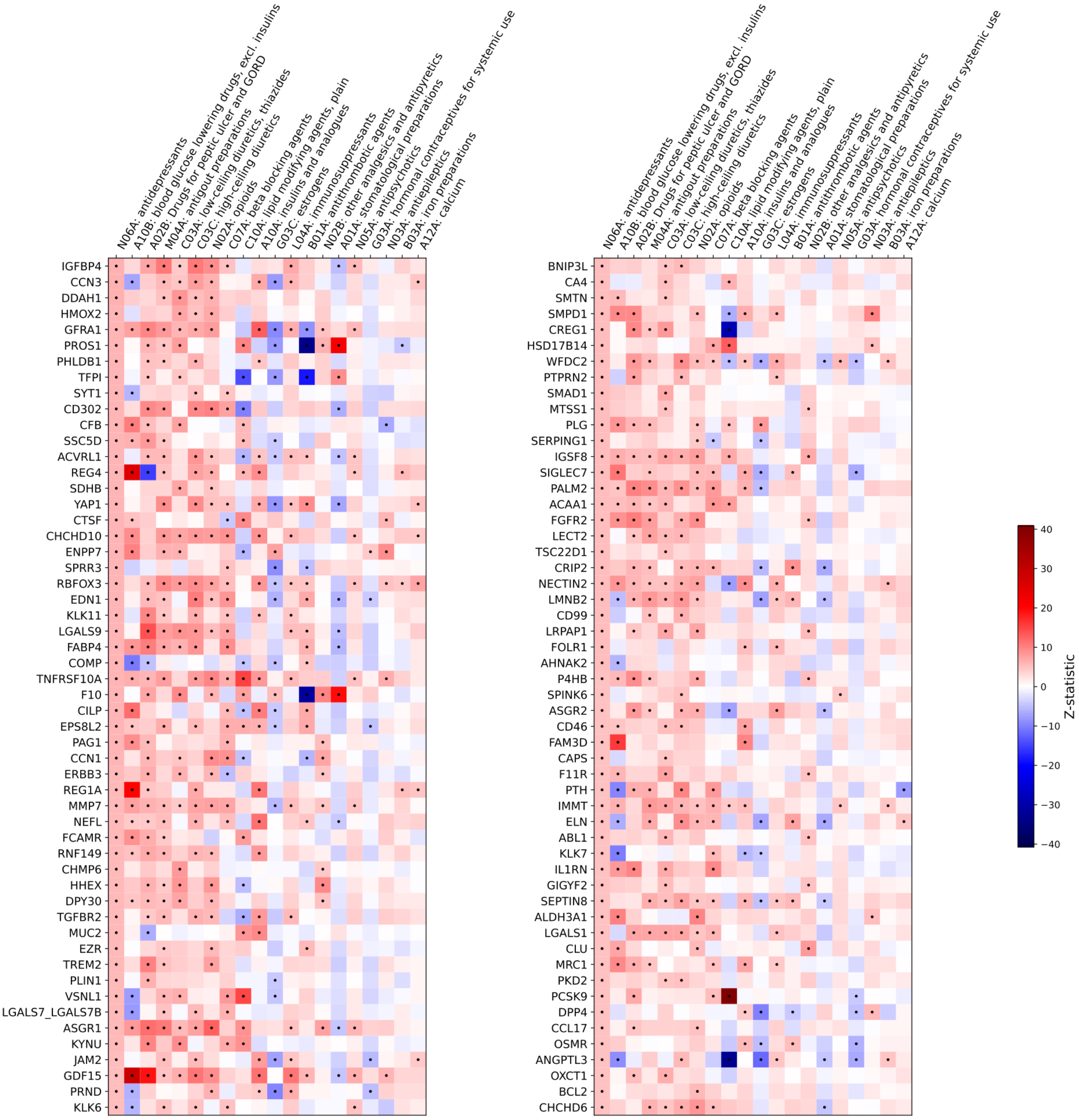


**Supplementary Figure 8 Heatmap comparing the Z-statistics of protein associations for antidepressants and non-antidepressant medication categories.**

The heatmap displays the Z-statistics of 108 proteins significantly associated with antidepressant use, compared across 19 non-antidepressant medication categories. The x-axis represents non-antidepressant medication categories, and the y-axis denotes proteins. Sequential red and blue colours represent the magnitude and direction of protein associations (Z-statistics) with each medication category. Dots within the heatmap cells indicate statistically significant associations ($p < 1.71 \times 10^{-5}$).

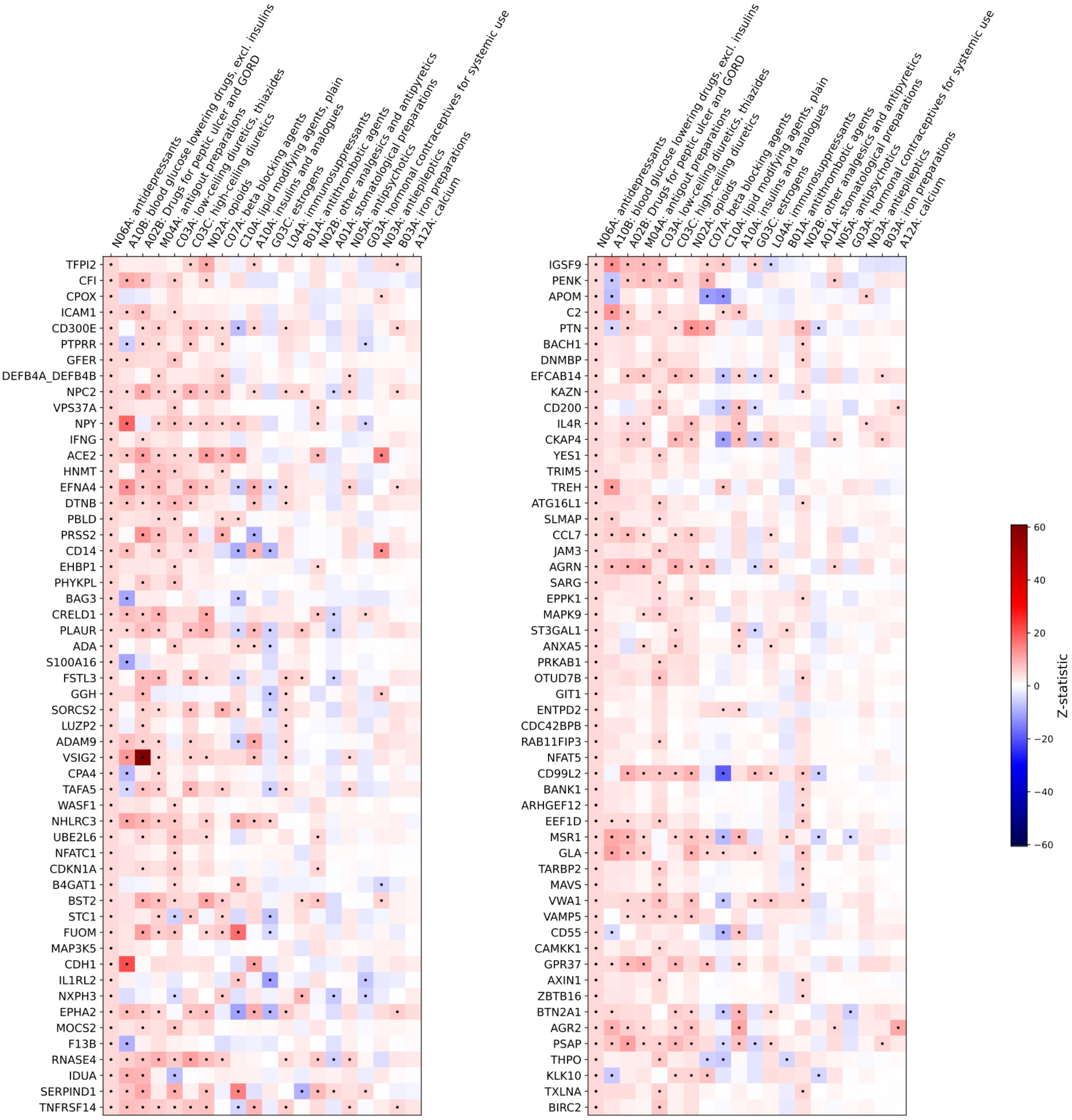


**Supplementary Figure 9 Heatmap comparing the Z-statistics of protein associations for antidepressants and non-antidepressant medication categories.**

The heatmap displays the Z-statistics of 108 proteins significantly associated with antidepressant use, compared across 19 non-antidepressant medication categories. The x-axis represents non-antidepressant medication categories, and the y-axis denotes proteins. Sequential red and blue colours represent the magnitude and direction of protein associations (Z-statistics) with each medication category. Dots within the heatmap cells indicate statistically significant associations ($p < 1.71 \times 10^{-5}$).

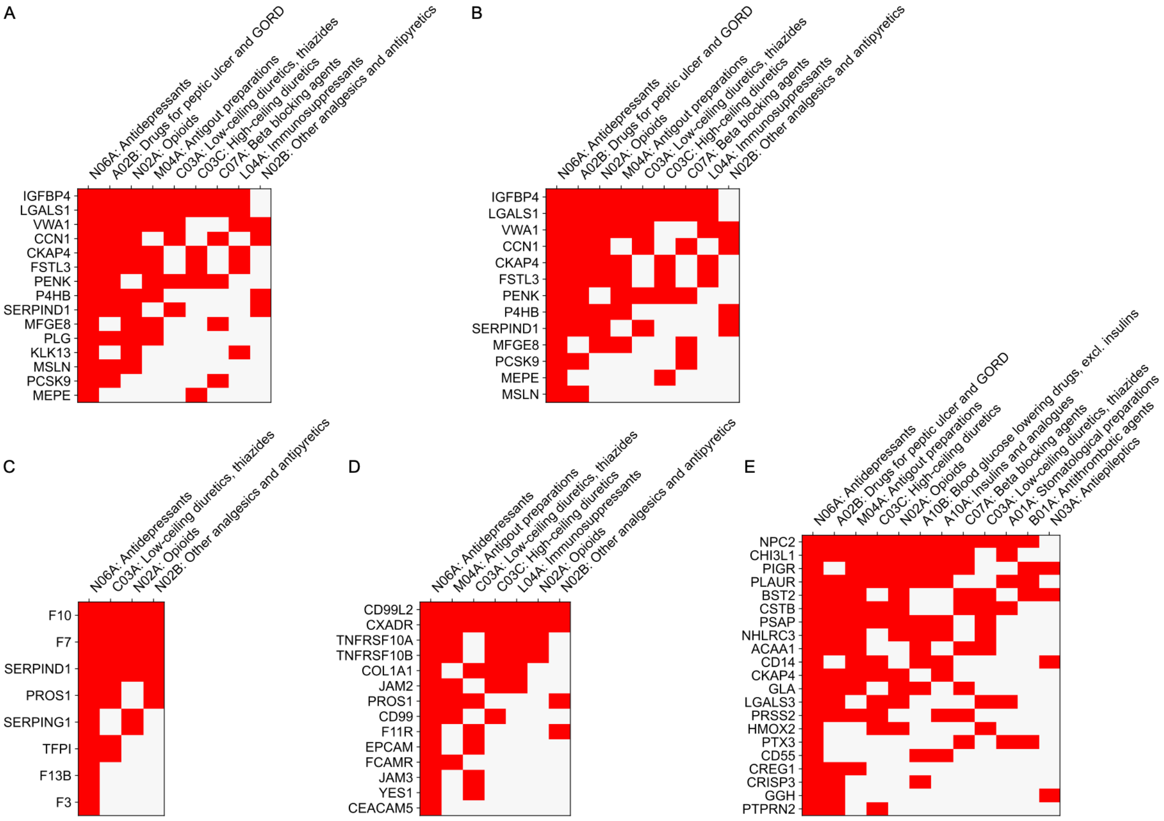



**Supplementary Figure 10 Heatmap of antidepressant (N06A)-associated proteins and overlapping proteins across other medication categories contributing to the enrichment of the canonical pathways shown in Figure 6.**
A. Proteins enriched in regulation of insulin-like growth factor (IGF) transport and uptake by IGFBPs. B. Proteins enriched in post-translational protein phosphorylation. C. Proteins enriched in formation of Fibrin Clot (Clotting Cascade). D. Proteins enriched in cell surface interactions at the vascular wall. E. Proteins enriched in neutrophil degranulation.

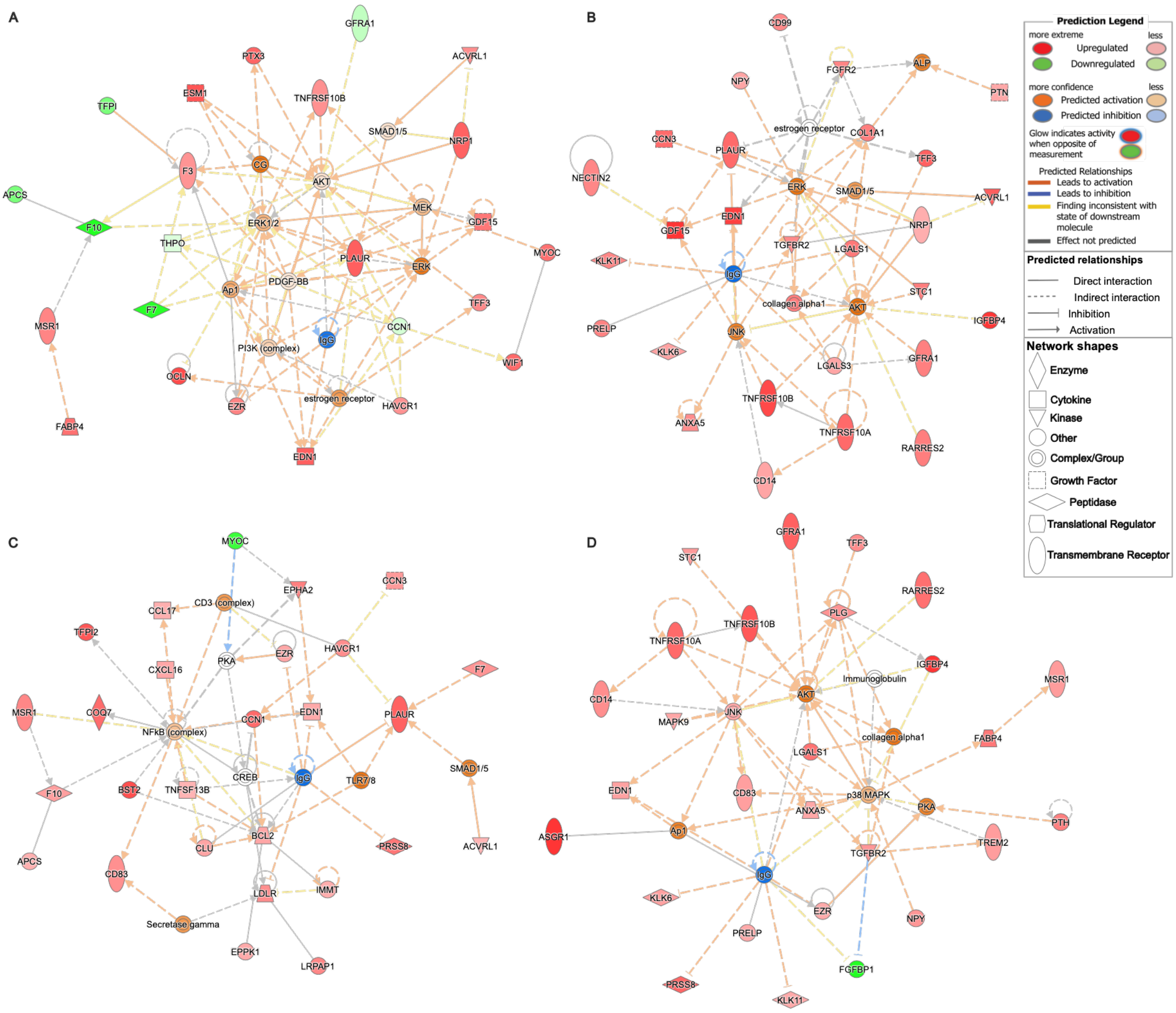


**Supplementary Figure 11 Molecular interaction networks from overlapping proteins between antidepressants (N06A) and other drug classes.**
Networks were generated from overlapping proteins using Z-statistics and P-values derived from the corresponding PWAS of (**A**) antithrombotic agents (B01A), (**B**) high-ceiling diuretics (C03C), (**C**) opioids (N02A), and (**D**) antigout preparations (M04A). IPA network scores for (A)–(D) are 53, 52, 52, and 51, respectively.

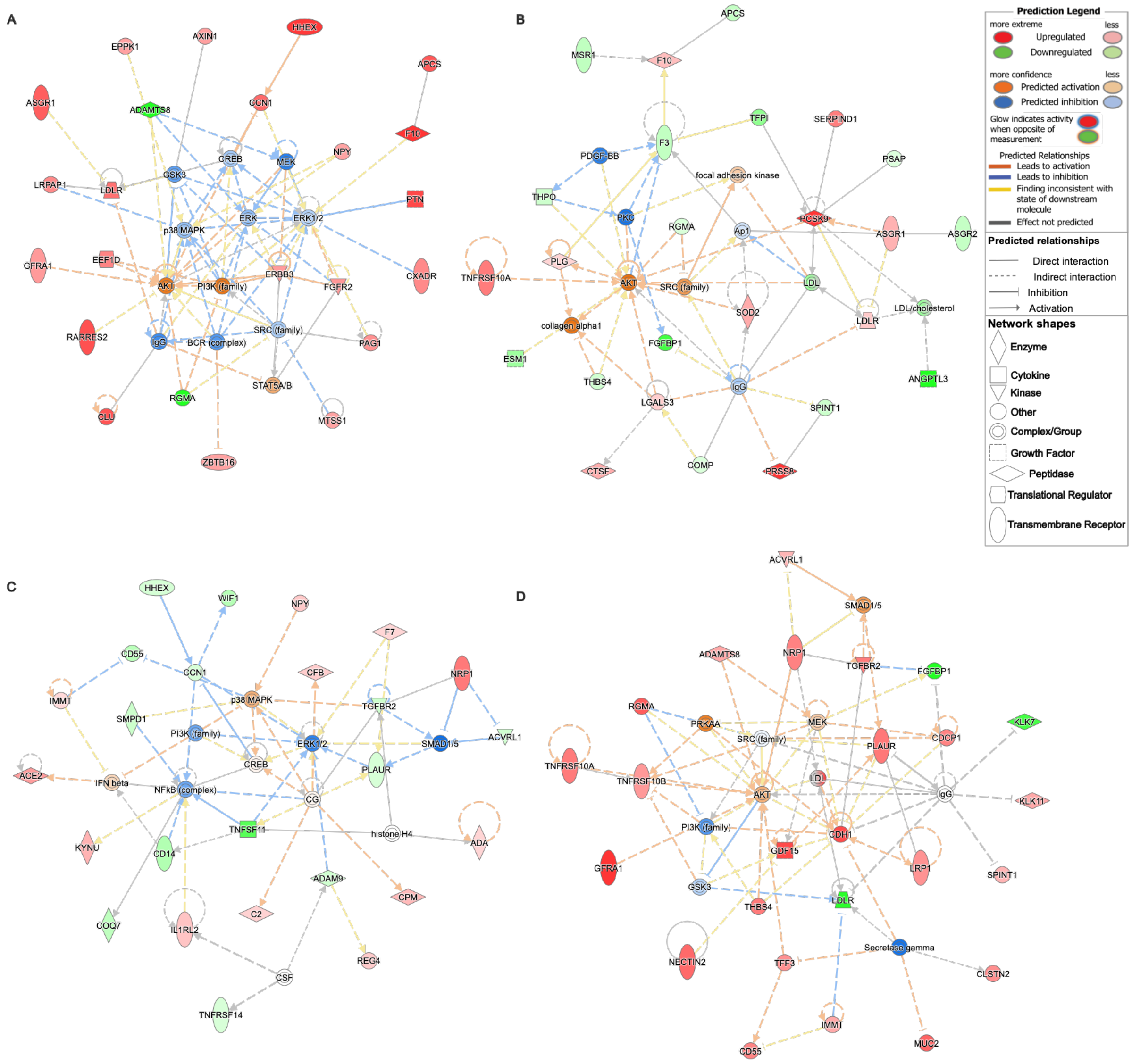


**Supplementary Figure 12 Molecular interaction networks from overlapping proteins between antidepressants (N06A) and other drug classes.**
Networks were generated from overlapping proteins using Z-statistics and P-values derived from the corresponding PWAS of (**A**) other analgesics and antipyretics (N02B), (**B**) lipid modifying agents, plain (C10A), (**C**) lipid modifying agents, plain (C10A), and (**D**) insulins and analogues (A10A). IPA network scores for (A)–(D) are 50, 49, 49, and 49, respectively.

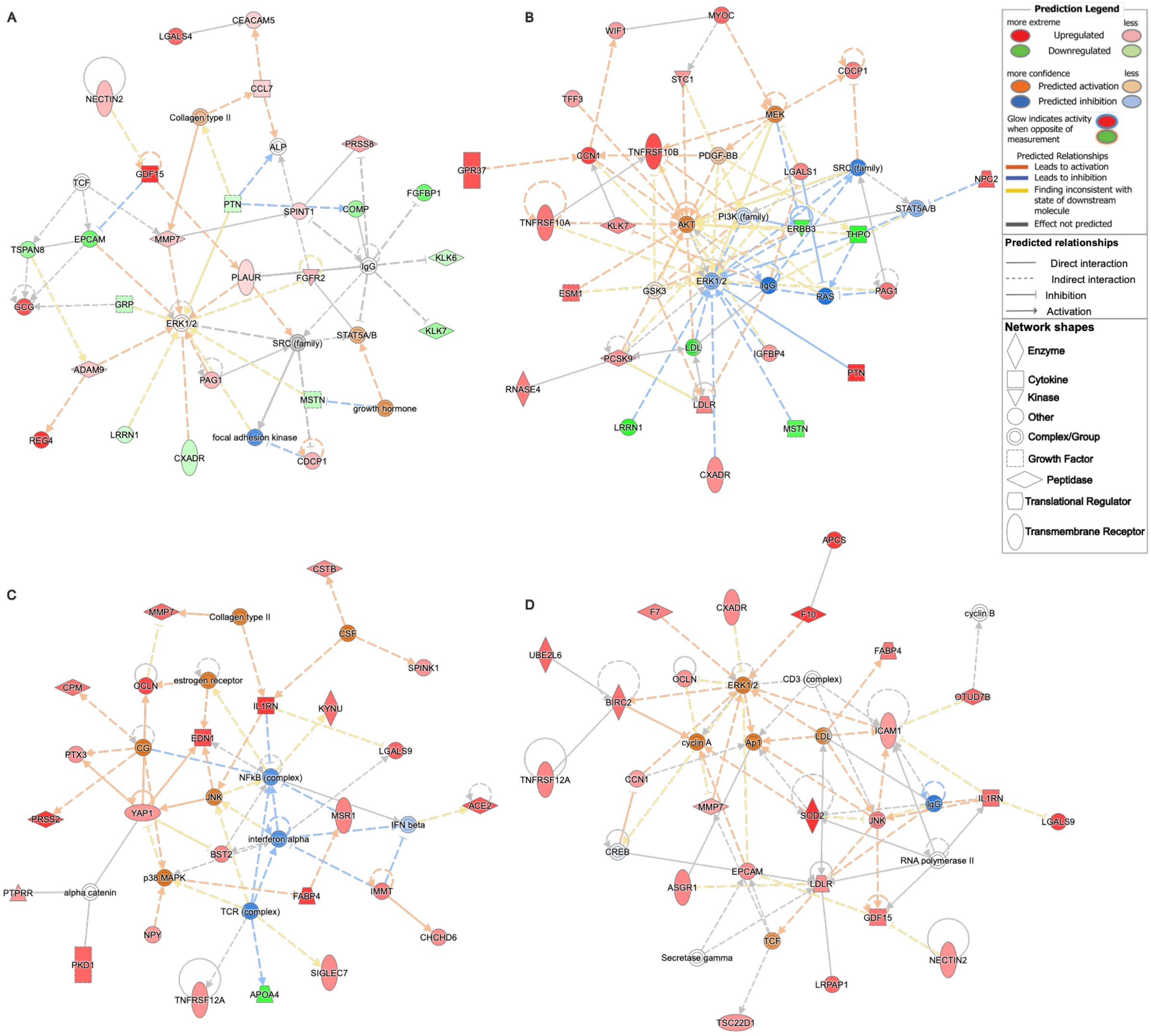


**Supplementary Figure 13 Molecular interaction networks from overlapping proteins between antidepressants (N06A) and other drug classes.**
Networks were generated from overlapping proteins using Z-statistics and P-values derived from the corresponding PWAS of (**A**) blood glucose lowering drugs, excl. insulins (A10B), (**B**) beta blocking agents (C07A), (**C**) beta blocking agents (C07A), and (**D**) low-ceiling diuretics, thiazides (C03A). IPA network scores for (A)–(D) are 47, 46, 46, and 41, respectively.

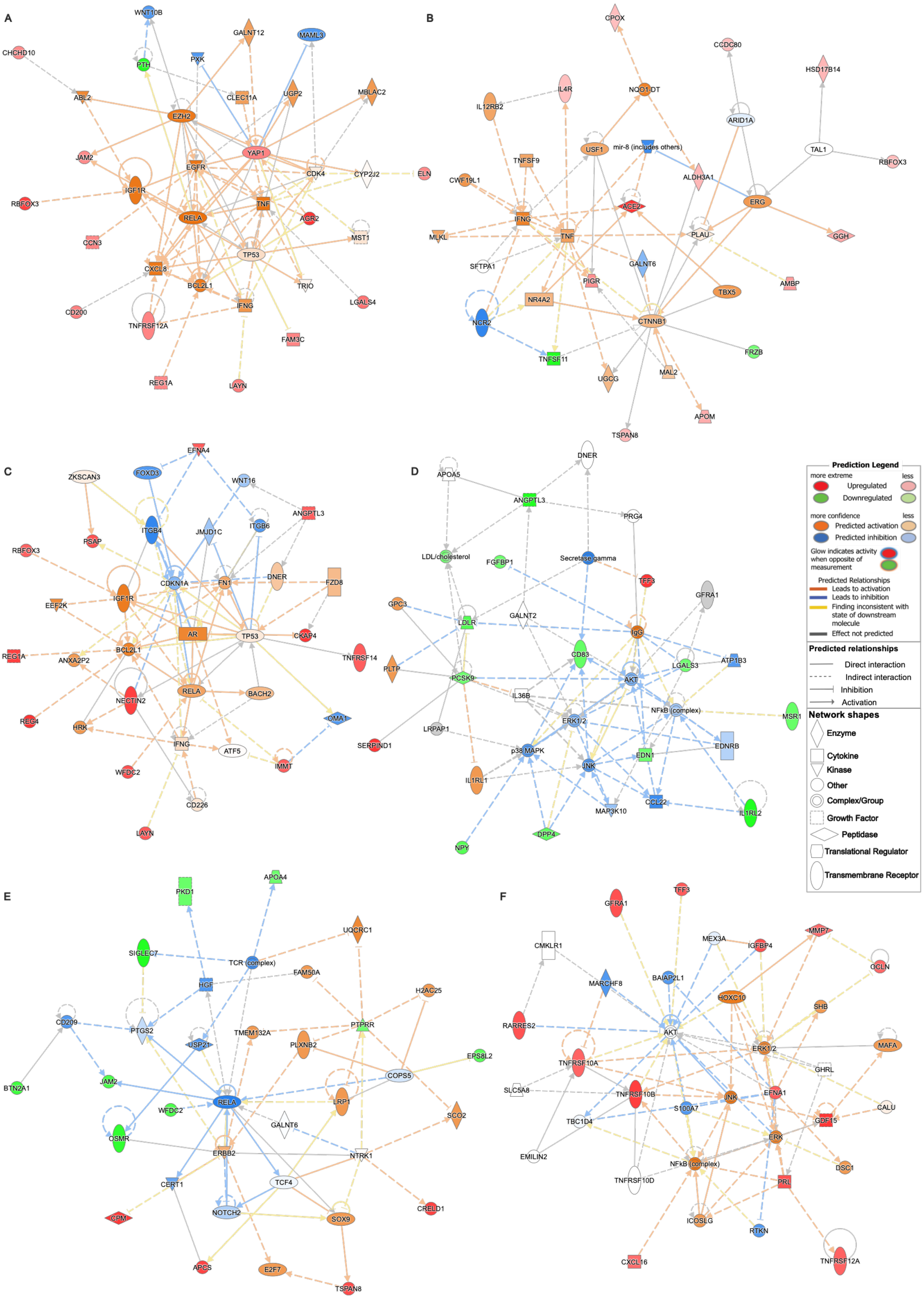


**Supplementary Figure 14 Molecular interaction networks from overlapping proteins between antidepressants (N06A) and other drug classes.**
Networks were generated from overlapping proteins using Z-statistics and P-values derived from the corresponding PWAS of (**A**) calcium (A12A), (**B**) antiepileptics (N03A), (**C**) iron preparations (B03A), (**D**) hormonal contraceptives for systemic use (G03A), (**E**) hormonal contraceptives for systemic use (G03A) and (**F**) antipsychotics (N05A). IPA network scores for (A)–(F) are 39, 31, 29, 28, 28, and 26, respectively.
